# Comparative Predictive Performance of 39 Multi-System Biomarkers/Indices for Incident Cardiovascular Disease: A Multi-Cohort Analysis

**DOI:** 10.64898/2026.12.09.26369975

**Authors:** Zexi Li, Xiu Qin, Lei Sun, Hua Xiao, Kai Yan, Yingying Guo, Hongjing Chen, Jiaqi He, Yufan Nan, Yuehong Wei, Haiyan Chen, Guang Hao

**Affiliations:** School of Public Health, Guangdong Pharmaceutical University, No. 283 Jianghai Avenue, Guangzhou, China 510632; Department of Epidemiology, Rollins School of Public Health, Emory University, 1518 Clifton Road NE, Atlanta, Georgia, USA 30322; Guangzhou Center for Disease Control and Prevention (Guangzhou Health Supervision Institute), No. 1 Qide Road, Guangzhou, China 510440; Department of Cardiology, The First Affiliated Hospital of Guangdong Pharmaceutical University, Guangzhou, China 510080

**Author notes:** Corresponding Author: Guang Hao, MD, PhD; No. 283 Jianghai Avenue, Guangzhou, Guangdong, China 510632, School of Public Health, Guangdong Pharmaceutical University.

**Keywords:** Cardiovascular Disease, Biomarkers, Predictive Value

## Abstract

**Objective:** To identify reliable biomarkers for early cardiovascular disease (CVD) risk assessment and prevention.

**Methods:** Data (2002-2022) were derived from five cohorts: Chinese Longitudinal Healthy Longevity Survey, China Health and Retirement Longitudinal Study, Survey of Health, Ageing and Retirement in Europe, Health and Retirement Study, and English Longitudinal Study of Ageing. Cox proportional hazards models evaluated 39 biomarkers for incident CVD and incremental value beyond the Framingham risk model. Discrimination and reclassification were assessed using change in Harrell’s concordance index (ΔC-index), integrated discrimination improvement (IDI), and net reclassification improvement (NRI), pooled via meta-analysis.

**Results:** Most biomarkers were significantly associated with CVD risk. Although cystatin C (CysC) and composite indices yielded the highest pooled ΔC-index, incremental value appeared only in Western populations. Waist circumference, triglyceride-glucose-body mass index (TyG-BMI), and triglyceride-glucose-waist circumference (TyG-WC) notably enhanced discrimination with significant IDI gains, whereas others yielded limited improvements. TyG-WC showed a significant IDI interaction (*P*-interaction < 0.05), with superiority specific to Eastern populations. TyG-BMI and waist circumference showed consistent performance across populations, with robust NRI and IDI gains.

**Conclusions:** Waist circumference, TyG-BMI, and TyG-WC consistently demonstrated the strongest predictive performance for CVD, whereas CysC and composite indices added value only in Western populations.

## 1. Introduction

Cardiovascular Disease (CVD) is one of the leading causes of morbidity and mortality worldwide. The number of CVD deaths increased globally from 13.1 million in 1990 to 19.2 million in 2023. The number of prevalent cases of CVD more than doubled since 1990, with 311 million prevalent cases of CVD in 1990 and 626 million prevalent cases in 2023 globally^1^. Despite continuous improvements in diagnosis and treatment, current strategies for CVD prevention and management still have prominent limitations. Biomarkers provide promising tools to optimize risk stratification and deliver personalized care^2, 3^. A growing body of evidence has validated the value of emerging cardiovascular biomarkers or indices in refining CVD risk assessment and clinical management^4^. Inflammatory markers including high-sensitivity C-reactive protein (hs-CRP), interleukin-6 (IL-6), and tumor necrosis factor-α (TNF-α ) are well-recognized predictors of cardiovascular events^5^. Furthermore, the triglyceride-glucose (TyG) index and its composite indices (e.g., triglyceride-glucose-body mass index (TyG-BMI), triglyceride-glucose-waist circumference (TyG-WC), and triglyceride-glucose-waist-to-height ratio (TyG-WHtR)) have demonstrated favorable clinical performance for predicting CVD risk^6–9^. Recently developed indices such as the C-reactive protein-triglyceride-glucose index (CTI)^10^ and triglyceride to high-density lipoprotein cholesterol ratio (TG/HDLC) have also been proven to be independently associated with vascular injury and incident CVD^11, 12^.

Although previous studies reported that multi-system biomarkers or indices are significantly associated with CVD risk and may offer additive value in prediction models^13^, the predictive value of the biomarkers has not been well evaluated. Adopting a multi-cohort design, the present study comprehensively evaluated the predictive value of 39 multi-system biomarkers/indices for CVD.

## 2. Methods

### 2.1. Study population

We used data from five cohorts, including two Chinese cohorts and three European/American cohorts: the Chinese Longitudinal Healthy Longevity Survey (CLHLS), the China Health and Retirement Longitudinal Study (CHARLS), the Survey of Health, Ageing and Retirement in Europe (SHARE), the Health and Retirement Study (HRS) in the United States, and the English Longitudinal Study of Ageing (ELSA). All cohorts adhered to the Declaration of Helsinki, obtained written informed consent, and received institutional ethics approval (Peking University for CHARLS and CLHLS; London Multicentre Research Ethics Committee for ELSA; University of Michigan for HRS; University of Mannheim [waves 1-4] and Max Planck Society [subsequent waves] for SHARE).

In light of the predominantly prospective designs and the multi-wave biomarker collection protocols, we prioritized the wave that afforded the most extensive biomarker information. For example, while the HRS commenced in 1992, the 2016 wave was selected for its inclusion of venous blood draws and its broader assay repertoire relative to other waves. We included observational data from the HRS (2016-2022), the CHARLS (2011-2020), the CLHLS (2011-2018), the ELSA (2002-2019), and the SHARE (2015-2022). Participants were excluded if they met any of the following criteria: (1) pre-existing CVD at baseline; (2) missing information on key covariates; or (3) missing blood biomarker measurements. After applying these exclusion criteria, a total of 21,200 participants were finally included for analysis, comprising 5,556 individuals from the HRS, 3,916 from the CHARLS, 1,393 from the CLHLS, 3,264 from the ELSA, and 7,071 from the SHARE **(Supplementary Figure 1).**

### 2.2. Definition of CVD

The primary outcome of this study was incident CVD. Across the five harmonized cohorts, CVD events were ascertained based on self-reported physician-diagnosed heart disease or stroke. In each wave of follow-up, participants were asked structured questions to identify new diagnoses since the last interview. The questions were formatted similarly to: “Have you been diagnosed by a doctor with heart disease, including angina, heart attack, congestive heart failure, and other heart problems?” and “Have you been diagnosed by a doctor with a stroke?”^14, 15^

### 2.3. Biomarker assessment

The biomarkers or indices included in this study cover four major physiological systems: metabolic, immune-inflammatory, renal, and cardiovascular systems. Biomarkers of the metabolic system consist of glucolipid metabolism indicators: low-density lipoprotein cholesterol (LDLC), triglycerides (TG), total cholesterol (TC), high-density lipoprotein cholesterol (HDLC), remnant cholesterol (RC), fasting plasma glucose (FPG), glycated hemoglobin (HbA1c); body fat distribution indicators: waist circumference (WC), hip circumference (HC), waist-to-height ratio (WHtR), waist-to-hip ratio (WHR); purine metabolism marker: uric acid (UA). We also incorporated the TyG index and its composite indices, including triglyceride-glucose-a body shape index (TyG-ABSI), triglyceride-glucose-weight-adjusted waist index (TyG-WWI), TyG-BMI, TyG-WC, triglyceride-glucose-C-reactive protein (TyG-CRP), triglyceride-glucose-white blood cell count (TyG-WBC), triglyceride-glucose-WHtR, triglyceride-glucose-atherogenic index of plasma (TyG-AIP). Additional metabolic composite indices, namely the glucose-to-triglyceride index (GTI), CTI, and atherogenic index of plasma (AIP), were applied to comprehensively evaluate insulin resistance and metabolic dysregulation.

Biomarkers of the immune-inflammatory system include basic inflammatory markers: C-reactive protein (CRP), white blood cell count (WBC), ratio of high-sensitivity C-reactive protein to albumin (CRP/ALB), monocyte count (MON); inflammatory cytokines: IL-6, interleukin-10 (IL-10), soluble tumor necrosis factor receptor (sTNFR); composite inflammatory indices: systemic immune-inflammation index (SII), systemic inflammation response index (SIRI), aggregate index of systemic inflammation (AISI), neutrophil to high-density lipoprotein cholesterol ratio (NHR).

Renal system biomarkers were adopted to assess kidney function, including cystatin C (CysC), estimated glomerular filtration rate (eGFR), and estimated glomerular filtration rate based on serum cystatin C (eGFR-CysC). The eGFR was calculated using the race-free Chronic Kidney Disease Epidemiology Collaboration (CKD-EPI) 2021 creatinine equation^16^.

Cardiovascular risk-related biomarkers are mainly atherosclerosis-associated lipid ratios, including TC/HDLC, LDLC/HDLC, and TG/HDLC. These lipid ratios are categorized into metabolic indicators and can comprehensively reflect the risk of incident CVD. The relevant indicators and calculation formulas are presented in **Supplementary Tables 2 and 3**^10, 17, 18^.

### 2.4. Covariates

Covariates included age, sex (male or female), marital status (married or otherwise), race/ethnicity (White or other), residential area (rural or urban), antihypertensive medication use (yes or no), antidiabetic medication use (yes or no), hypertension (yes or no), diabetes mellitus (yes or no), and physical activity (yes or no).

In the HRS and the SHARE, higher education was defined as a high school diploma or above (≥12 years of formal education). Current smokers were defined as individuals who reported currently smoking, and current drinkers were defined as participants who had consumed alcohol in the past three months. In the ELSA, higher education was defined as National Vocational Qualification (NVQ) Level 3 / General Certificate of Education Advanced Level (GCE A-Level) or above. Current smokers were defined as individuals who reported current smoking, and current drinkers were defined as participants who consumed alcohol at least once in the past week.

### 2.5. Statistical analysis

All analyses were conducted based on the framework of the Framingham cardiovascular risk model^19^. To maximize statistical power and minimize potential selection bias, missing covariate data were addressed using multiple imputation by chained equations (MICE). Multivariable Cox proportional hazards models were used to estimate hazard ratios (HRs) and 95% confidence intervals (CIs) for the longitudinal associations between biomarkers and incident CVD, with follow-up time defined from baseline to the wave of first-reported CVD or the final follow-up interview^20^. To determine the incremental predictive value of each biomarker over the Framingham risk score, the change in Harrell’s concordance index (ΔC-index), integrated discrimination improvement (IDI), and net reclassification improvement (NRI) were calculated. Discriminatory performance between nested Cox models was compared using paired Wald tests. Bootstrap resampling with 1,000 iterations was applied to derive robust 95% confidence intervals, with statistical significance defined as the proportion of bootstrap estimates crossing zero (two-tailed *P* < 0.05). In addition, a random forest model was conducted to examine the importance of those biomarkers or indices. A random-effects meta-analysis was conducted to pool the effect estimates from the five cohorts, and heterogeneity was evaluated using Cochran’s Q test and the *I²* statistic. Sensitivity analyses were undertaken to test the robustness of the results: (1) all analyses were repeated after excluding participants with CVD events identified at the first wave; (2) after excluding those with prevalent hypertension or diabetes at baseline. To address multicollinearity and non-linear associations, a two-stage machine learning approach was applied. First, least absolute shrinkage and selection operator (LASSO) logistic regression with 10-fold cross-validation retained predictors with non-zero coefficients at the minimum binomial deviance (λ_min_). Second, random forest models were fitted using these LASSO-selected features, with variable importance ranked by the Mean Decrease Gini index within each cohort. Pre-specified subgroup analyses stratified the cohorts by geographic region (Eastern [CHARLS and CLHLS] vs. Western [HRS, SHARE, and ELSA]) and sex (male vs. female) to evaluate potential effect modification. To externally validate prediction values of the top-performing biomarkers in Western populations, we analyzed the National Health and Nutrition Examination Survey (NHANES 1999-2002) data linked to the National Death Index through 2019, with CVD mortality as the outcome. All statistical analyses were carried out using R software (version 4.5.2). A *P* value < 0.05 was considered statistically significant.

## 3. Results

### 3.1. General characteristics

The mean (SD) age was 67.62 (9.96) years in the HRS, 58.30 (8.99) years in the CHARLS, 82.16 (12.59) years in the CLHLS, 58.48 (6.52) years in the ELSA, and 65.76 (8.47) years in the SHARE (**Supplementary Table 1)**. The majority of the biomarkers or indices were significantly associated with incident CVD risk **(Supplementary Table 4)**.

### 3.2. Predictive values of biomarkers

The baseline Framingham risk model demonstrated moderate discrimination across all cohorts (C-index: 0.623-0.683). Upon the addition of individual biomarkers, the change in C-index (ΔC-index) ranged from −0.0011 to 0.0113 **(Supplementary Table 5)**. TyG-BMI, TyG-WC, WC, and WHtR significantly improved both NRI and IDI in the CHARLS (all *P* < 0.05). CysC was the strongest predictor in the HRS, alongside significant improvements from WC; CRP and WC showed the greatest reclassification improvements in the ELSA; and CRP, CysC, and HbA1c consistently enhanced risk prediction in the SHARE **(Supplementary Table 6)**.

We performed a meta-analysis (27 had available data in at least two cohorts) to systematically evaluate the incremental predictive values of the biomarkers/indices for incident CVD. Most of the included biomarkers/indices were significantly associated with a higher risk of CVD **(Figure 1 and Supplementary Table 7)**. The top 10 biomarkers ranked by ΔC-index are shown in **Figure 2**. eGFR-CysC and sTNFR showed the largest significant improvement (*P* < 0.05), although those two indices are available only in the HRS. Among the other indices, WC showed a significant improvement in predictive performance (ΔC-index = 0.0027, *P* = 0.039), followed by TyG-BMI and TyG-WC. Consistently, WC, TyG-BMI, and TyG-WC had statistically significant improvement in pooled NRI and IDI (all *P* < 0.05). CysC yielded a statistically significant improvement in NRI and a borderline significant improvement in IDI (*P* = 0.087) **(Figure 3)**. HC, SIRI, and AISI also showed potential additional prediction value, but data were available in only one cohort. Details were presented in **Supplementary Table 7**.

**Figure 1.**
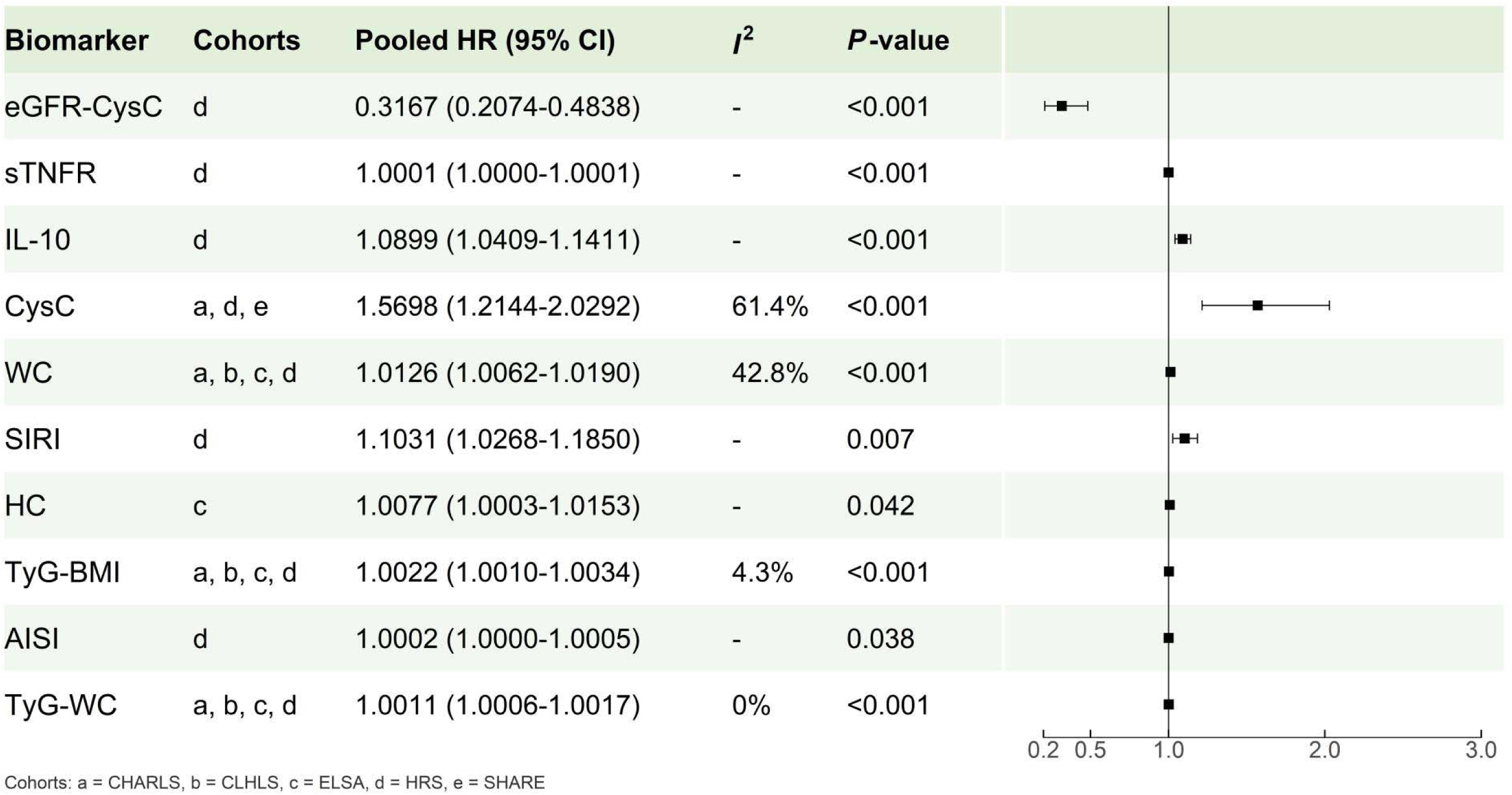
**Meta-analytic evaluation of longitudinal biomarker associations with incident cardiovascular disease**. Abbreviations: eGFR-CysC: Estimated glomerular filtration rate based on serum cystatin C; sTNFR: Soluble tumour necrosis factor receptor; IL-10: Interleukin-10; CysC: Cystatin C; WC: Waist circumference; SIRI: Systemic inflammation response index; HC: Hip circumference; TyG-BMI: Triglyceride-glucose-body mass index; AISI: Aggregate index of systemic inflammation; TyG-WC: Triglyceride-glucose-waist circumference; HRS: Health and Retirement Study; CHARLS: China Health and Retirement Longitudinal Study; CLHLS: Chinese Longitudinal Healthy Longevity Survey; ELSA: English Longitudinal Study of Ageing; SHARE: Survey of Health, Ageing and Retirement in Europe. Pooled HR (95% CI): pooled hazard ratio and 95% confidence interval; *I²*: heterogeneity statistic; Cohorts: a = CHARLS, b = CLHLS, c = ELSA, d = HRS, e = SHARE; random-effects meta-analysis was used to pool association estimates from multiple cohorts. Adjusted for age, sex, smoking, total cholesterol, antihypertensive medication, high-density lipoprotein cholesterol, and diabetes.

**Figure 2.**
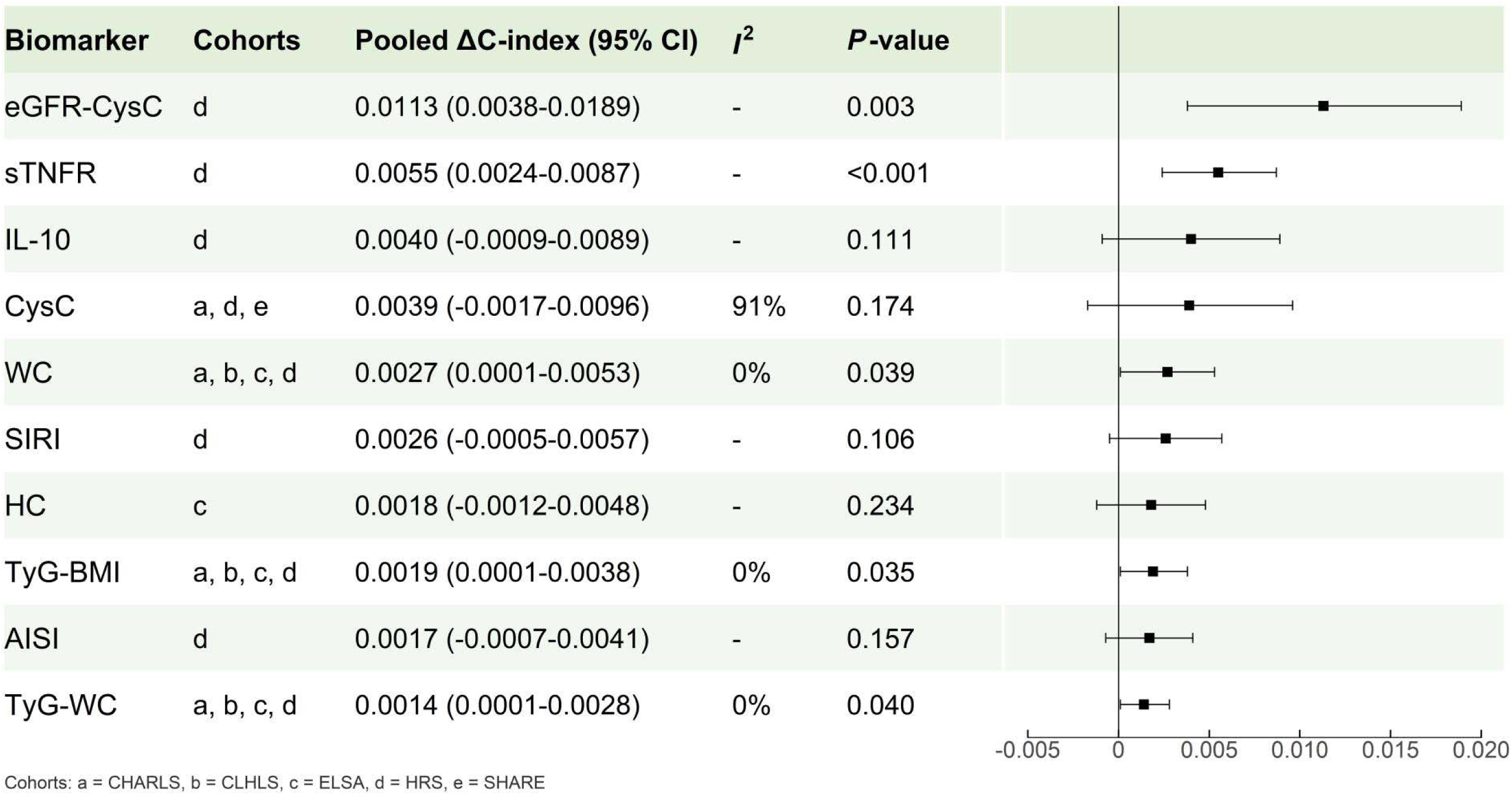
**Meta-analysis of the incremental predictive value (ΔC-index) of biomarkers for incident cardiovascular disease**. Abbreviations: eGFR-CysC: Estimated glomerular filtration rate based on serum cystatin C; sTNFR: Soluble tumour necrosis factor receptor; IL-10: Interleukin-10; CysC: Cystatin C; WC: Waist circumference; SIRI: Systemic inflammation response index; HC: Hip circumference; TyG-BMI: Triglyceride-glucose-body mass index; AISI: Aggregate index of systemic inflammation; TyG-WC: Triglyceride-glucose-waist circumference; HRS: Health and Retirement Study; CHARLS: China Health and Retirement Longitudinal Study; CLHLS: Chinese Longitudinal Healthy Longevity Survey; ELSA: English Longitudinal Study of Ageing; SHARE: Survey of Health, Ageing and Retirement in Europe. Pooled ΔC-index (95% CI): pooled change in Harrell’ s concordance index and 95% confidence interval; *I*²: heterogeneity statistic; Cohorts: a = CHARLS, b = CLHLS, c = ELSA, d = HRS, e = SHARE; random-effects meta-analysis was used to pool incremental discrimination estimates from multiple cohorts. Adjusted for age, sex, smoking, total cholesterol, antihypertensive medication, high-density lipoprotein cholesterol, and diabetes.

**Figure 3.**
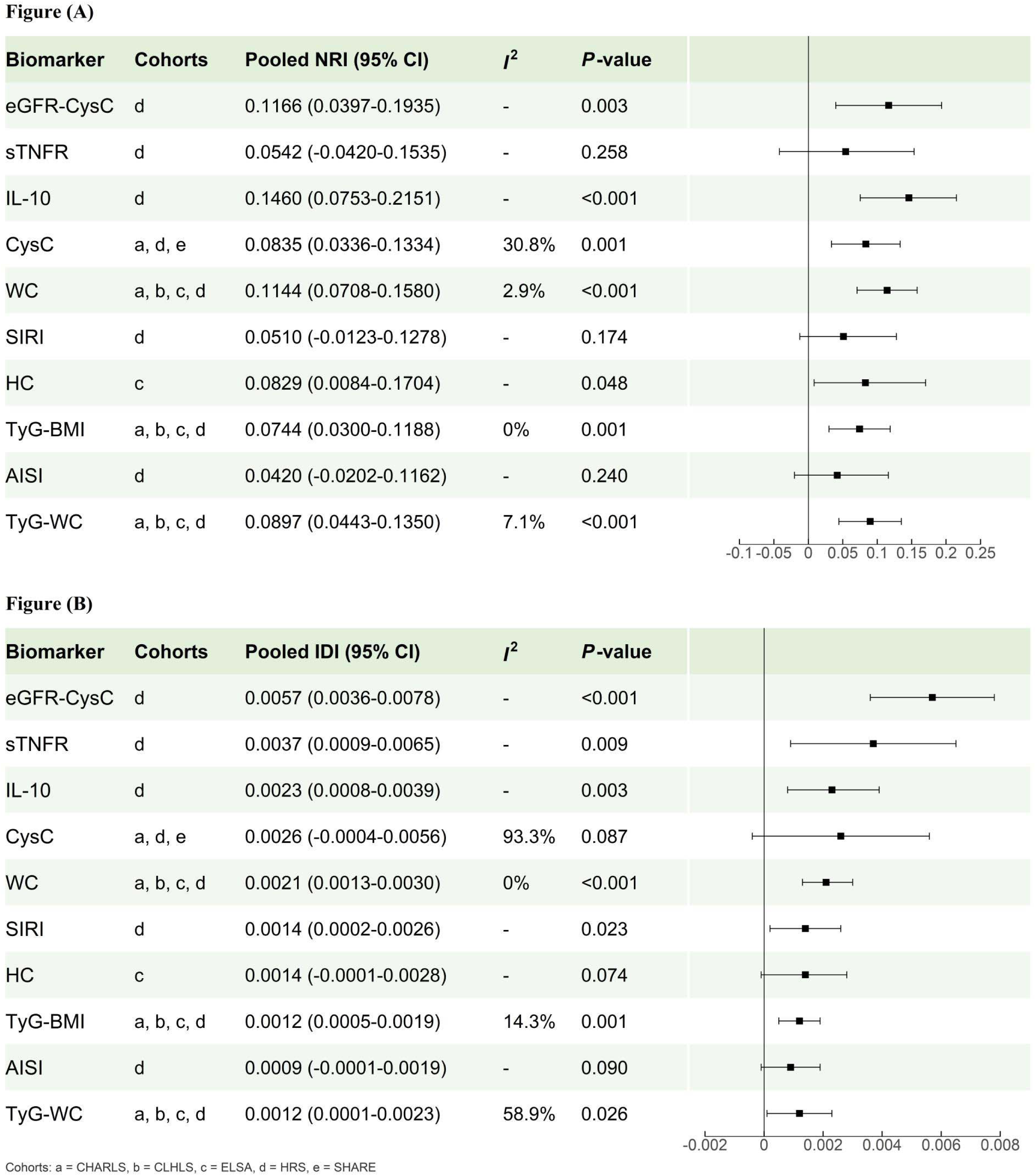
Meta-analysis of risk reclassification (NRI and IDI) of biomarkers for incident cardiovascular disease. Abbreviations: eGFR-CysC: Estimated glomerular filtration rate based on serum cystatin C; sTNFR: Soluble tumour necrosis factor receptor; IL-10: Interleukin-10; CysC: Cystatin C; WC: Waist circumference; SIRI: Systemic inflammation response index; HC: Hip circumference; TyG-BMI: Triglyceride-glucose-body mass index; AISI: Aggregate index of systemic inflammation; TyG-WC: Triglyceride-glucose-waist circumference; HRS: Health and Retirement Study; CHARLS: China Health and Retirement Longitudinal Study; CLHLS: Chinese Longitudinal Healthy Longevity Survey; ELSA: English Longitudinal Study of Ageing; SHARE: Survey of Health, Ageing and Retirement in Europe. Pooled NRI (95% CI) / Pooled IDI (95% CI): Pooled NRI/IDI with 95% confidence interval; *I*²: heterogeneity statistic; Cohorts: a = CHARLS, b = CLHLS, c = ELSA, d = HRS, e = SHARE; random-effects meta-analysis was applied for cross-cohort pooled estimates. Adjusted for age, sex, smoking, total cholesterol, antihypertensive medication, high-density lipoprotein cholesterol, and diabetes.

### 3.3. Subgroup analyses and sensitivity analyses

**Table 1** presented a subgroup analysis comparing Eastern and Western cohorts, assessing the incremental predictive value of the four potential biomarkers above. TyG-WC showed a significant population interaction for IDI (*P*-interaction = 0.020), with discrimination improvement specifically observed in Eastern populations (*P* < 0.001). CysC showed incremental value only in Western populations, without significant IDI or NRI gains in Eastern populations. TyG-BMI and WC exhibited stable improvements in both Western and Eastern populations, with no significant interactions. Furthermore, sex-stratified subgroup analyses revealed consistent predictive performance between males and females (all *P*-interaction > 0.05; **Supplementary Table 10**).

**Table 1.** Incremental predictive value of biomarkers for cardiovascular disease by geographic region.

| Biomarker | Metric | Western (n = 3 cohorts) |  | Eastern (n = 2 cohorts) |  | *I²* (%) W / E | *P*-interaction |
|  |  | Pooled estimate (95% CI) | *P* | Pooled estimate (95% CI) | *P* |  |  |
|---|---|---|---|---|---|---|---|
| TyG-WC | △C-index | 0.0013 (-0.0001, 0.0027) | 0.075 | 0.0036 (-0.0018, 0.0090) | 0.189 | 0% / 0% | 0.414 |
|  | IDI | 0.0006 (-0.0000, 0.0012) | 0.063 | 0.0026 (0.0010, 0.0041) | <0.001*** | 0% / 0% | 0.020* |
|  | NRI | 0.0614 (0.0069, 0.1159) | 0.027* | 0.1361 (0.0651, 0.2070) | <0.001*** | 0% / 0% | 0.102 |
| TyG-BMI | △C-index | 0.0020 (-0.0001, 0.0040) | 0.058 | 0.0019 (-0.0021, 0.0060) | 0.352 | 0% / 0% | 0.992 |
|  | IDI | 0.0010 (0.0002, 0.0018) | 0.014* | 0.0016 (0.0004, 0.0029) | 0.008** | 0% / 0% | 0.381 |
|  | NRI | 0.0542 (-0.0011, 0.1095) | 0.055 | 0.1110 (0.0365, 0.1855) | 0.004** | 0% / 0% | 0.231 |
| WC | △C-index | 0.0023 (-0.0006, 0.0051) | 0.114 | 0.0047 (-0.0015, 0.0108) | 0.136 | 0% / 0% | 0.491 |
|  | IDI | 0.0019 (0.0009, 0.0030) | <0.001*** | 0.0025 (0.0005, 0.0045) | 0.015* | 0% / 40% | 0.633 |
|  | NRI | 0.0919 (0.0384, 0.1453) | <0.001*** | 0.1547 (0.0833, 0.2261) | <0.001*** | 0% / 0% | 0.168 |
| CysC | △C-index | 0.0063 (-0.0013, 0.0140) | 0.104 | 0.0002 (-0.0014, 0.0018) | 0.819 | 78.2% / - | 0.123 |
|  | IDI | 0.0039 (0.0010, 0.0068) | 0.009** | 0.0002 (-0.0003, 0.0007) | 0.410 | 78.4% / - | 0.016* |
|  | NRI | 0.0997 (0.0363, 0.1631) | 0.002** | 0.0444 (-0.0352, 0.1240) | 0.275 | 41.4% / - | 0.286 |

Abbreviations: Δ C-index: change in Harrell’s concordance index; IDI: integrated discrimination improvement; NRI: net reclassification improvement; CI: confidence interval; *I²*: heterogeneity statistic; TyG-WC: TyG-waist circumference; TyG-BMI: TyG-body mass index; WC: Waist circumference; CysC: Cystatin C.
*P*-interaction values were obtained using random-effects meta-regression comparing region-specific estimates. When only one cohort was available within a region (i.e., CHARLS in the Eastern region for CysC), between-study heterogeneity (*I²*) within that region was not estimable (indicated as “-”), and the regional estimate reflects the single-cohort effect.
Western cohorts: HRS (USA), ELSA (UK), SHARE (Europe) / Eastern cohorts: CHARLS, CLHLS (China);
Values are pooled estimates (95% CI) from random-effects meta-analysis within each region. \* *p* < 0.05; \*\* *p* < 0.01; \*\*\* *p* < 0.001;
Adjusted for age, sex, smoking, total cholesterol, antihypertensive medication, high-density lipoprotein cholesterol, and diabetes.

After excluding participants with CVD events identified at the first wave or those with prevalent hypertension or diabetes at baseline, the results remained similar **(Supplementary Figures 2-7 and Supplementary Tables 8-9)**. The two-stage LASSO and Random Forest confirmed the importance of the four key indicators identified in the primary analysis **(Supplementary Figure 8)**. WC retained high importance across multiple cohorts, while TyG-BMI ranked among the top five features in the ELSA. CysC and eGFR-CysC ranked in the top three in Western cohorts, reinforcing the region-specific predictive value of CysC-based metrics.

To further confirm the prognostic values of the top-performing biomarkers in Western populations, the NHANES (n = 3,412; 400 CVD deaths; and median follow-up 18.25 years) study was analyzed **(Supplementary Figures 9-11)**. Consistently, eGFR-CysC was independently associated with cardiovascular mortality (*P* < 0.001), with the best prediction value (ΔC-index = 0.0110, *P* < 0.001; IDI = 0.0305, *P* < 0.001; and NRI = 0.2838, *P* < 0.001), followed by modest improvements from CysC, SIRI, and WC.

## 4. Discussion

In this study, we systematically compared the predictive performance of 39 biomarkers or indices for incident CVD using data from five large prospective cohort studies. WC, TyG-BMI, and TyG-WC consistently demonstrated the most robust predictive performance for CVD; while CysC provided notable region-specific predictive value, with superior discriminative performance observed in Western populations.

Obesity is a multifactorial metabolic disorder generally assessed using BMI and WC. In our comprehensive evaluation, WC emerged as the absolute top-performing single predictor across multiple metrics. As a validated marker of central obesity, WC outperforms BMI in screening cardiometabolic risk, since BMI only reflects overall body adiposity^21–24^. Nevertheless, traditional anthropometric indicators have limited predictive efficacy for cardiometabolic risk. Therefore, the TyG index, a well-established surrogate for insulin resistance (IR)^25^, has been combined with anthropometric parameters to generate a series of composite indices, including TyG-BMI and TyG-WC^26–28^. In our analysis, both TyG-BMI and TyG-WC showed significant ability to predict CVD risk. As a critical pathophysiological link between obesity and CVD, IR disrupts glucose metabolism and increases CVD risk via multiple pathways, including the activation of inflammatory cascades, progression of atherosclerotic lesions, and vascular endothelial dysfunction^29, 30^. Our findings showed that the composite indices derived from the TyG index, particularly TyG-BMI and TyG-WC, performed better in predicting CVD. TyG-BMI mirrors the synergistic effects of abnormal glucose metabolism, dyslipidemia, and obesity, and numerous studies have confirmed its association with elevated CVD risk^31^. TyG-WC further incorporates parameters of abdominal obesity, enabling a more comprehensive evaluation of the synergism between insulin resistance and visceral fat accumulation^32^.

As an endogenous marker of renal function, CysC has been identified as a promising prognostic indicator for multiple diseases^33, 34^, and it also exhibits strong predictive value for CVD risk in the present study, particularly in Western populations. This observed regional and ethnic heterogeneity is corroborated by recent comparative epidemiological evidence. Notably, Eastwood *et al*. reported that Cystatin C-based estimates of kidney function were significantly associated with cardiovascular outcomes and improved risk prediction exclusively in European populations, whereas null associations were observed in South Asian cohorts^35^. This discrepancy may be attributable to fundamental ethnic variations in baseline body composition, metabolic setpoints, and visceral adiposity distribution between Caucasian and Asian populations. Such physiological differences could differentially modulate the systemic inflammation and endothelial stress signals captured by CysC. Beyond its primary role in eGFR, CysC reflects a broad spectrum of pathophysiological changes extending far beyond renal impairment^36, 37^. Accumulating evidence shows that elevated CysC levels are accompanied by inflammation, oxidative stress, and endothelial dysfunction. These pathological processes are not only linked to kidney disorders, but also act as key mediators driving the progression of CVD and metabolic disorders such as metabolic syndrome^38–41^. Notably, eGFR-CysC and inflammatory indices (sTNFR and SIRI) exhibited the highest incremental predictive value ( Δ C-index, NRI, and IDI) predominantly in Western cohorts, surpassing conventional metabolic indices. This superiority reflects their respective capacities to precisely capture subclinical vascular damage and profound systemic inflammation^42, 43^. Unlike creatinine, which is confounded by muscle mass and sarcopenia, CysC is constitutively expressed by all nucleated cells, enabling eGFR-CysC to sensitively capture occult microvascular injury and refine risk reclassification^44–46^.

The major strengths of this study include its large-scale, multi-cohort design spanning both Eastern and Western populations and external mortality validation in the NHANES, which provides exceptional statistical power and enables robust evaluation.

### 4.1 Limitations

Several limitations of the present study should be acknowledged. First, the ascertainment of CVD events relied on physician-reported diagnoses, which may introduce recall bias and interval censoring; however, defining follow-up time by interview waves in Cox models is an established convention in prospective aging cohorts^20^, and registry-linked fatal outcomes in the NHANES mitigated this concern. Second, all predictive indicators were measured only once at baseline. Accordingly, our findings merely reflect the predictive value of baseline risk profiles and fail to capture the effects of dynamic changes in these metabolic markers during follow-up. Third, differential predictive values of the biomarkers were observed between Western and Eastern populations, possibly attributable to racial differences. However, these findings should be interpreted with caution, given the limited data available in this study. Additionally, since participants were predominantly middle-aged and older adults with a limited age range, the generalizability of our results to younger populations remains unclear.

## 5. Conclusion

WC, TyG-BMI, and TyG-WC consistently exhibited the most robust predictive capacity for incident CVD. Although CysC and composite indices demonstrated promising predictive potential, their incremental predictive value was only observed in Western populations. These results offer valuable evidence for the identification of high-risk individuals at the community level.

## Data Availability

The data underlying this article are publicly available from the official repositories of the respective cohorts: HRS (https://hrs.isr.umich.edu/), CHARLS (https://charls.pku.edu.cn/), CLHLS (https://opendata.pku.edu.cn/), ELSA (https://www.elsa-project.ac.uk/), SHARE (https://share-eric.eu/), and NHANES (https://www.cdc.gov/nchs/nhanes/).

https://opendata.pku.edu.cn/

https://www.elsa-project.ac.uk/

https://share-eric.eu/

https://www.cdc.gov/nchs/nhanes/

## Acknowledgements

The authors thank the participants, investigators, and research teams of the CHARLS, CLHLS, ELSA, HRS, SHARE, and NHANES studies for making their data publicly available.

## Author contributions

**Zexi Li**: Conceptualization, Data curation, Formal analysis, Methodology, Visualization, Writing - original draft. **Xiu Qin**: Data curation, Formal analysis, Visualization. **Lei Sun**: Data curation, Formal analysis, Visualization. **Hua Xiao**: Data curation, Formal analysis, Visualization. **Kai Yan**: Data curation, Validation. **Yingying Guo**: Data curation, Validation. **Hongjing Chen**: Data curation, Validation. **Jiaqi He**: Data curation, Validation. **Yufan Nan**: Data curation, Validation. **Yuehong Wei**: Data curation, Validation. **Haiyan Chen**: Data curation, Validation. **Guang Hao**: Conceptualization, Methodology, Project administration, Supervision, Writing - review & editing.

## Statements and Declarations

### Ethical considerations

This study is a secondary analysis of de-identified, publicly available cohort datasets. All original cohort studies were approved by their respective institutional ethics committees: Peking University Biomedical Ethics Review Committee (CHARLS and CLHLS), London Multicentre Research Ethics Committee (ELSA), University of Michigan Institutional Review Board (HRS), Ethics Committee of the University of Mannheim and Ethics Council of the Max Planck Society (SHARE), and National Center for Health Statistics Research Ethics Review Board (NHANES). Because only anonymized public data were analyzed, additional institutional ethical approval was not required for the present study.

## Consent to participate

Written informed consent to participate was obtained from all participants or their legal representatives in each original cohort study prior to data collection.

## Consent for publication

Not applicable.

## Supplementary material

Supplementary Tables 1-10

Supplementary Figures 1-11

