## Supplemental tables 1-10 for "Comparative Predictive Performance of 39 Multi-System Biomarkers/Indices for Incident Cardiovascular Disease: A Multi-Cohort Analysis"

**Supplementary Table 1. Baseline characteristics of study participants across five prospective cohorts (2002–2022).**

| **Characteristics** | **HRS** | **CHARLS** | **CLHLS** | **ELSA** | **SHARE** |
| --- | --- | --- | --- | --- | --- |
| No. | 5556 | 3916 | 1393 | 3264 | 7071 |
| Median follow-up time, years | 5.66 (1.03) | 8.61 (1.01) | 5.71 (1.04) | 14.41 (3.62) | 6.54 (1.34) |
| Age, year | 67.62 (9.96) | 58.30 (8.99) | 82.16 (12.59) | 58.48 (6.52) | 65.76 (8.47) |
| Female, % | 3604 (64.87) | 2143 (54.72) | 580 (41.64) | 1799 (55.12) | 4385 (62.01) |
| Married, % | 5298 (95.36) | 3531 (90.17) | 670 (48.10) | 2541 (77.85) | 5062 (71.59) |
| High-level education, % | 4424 (79.63) | 1170 (29.88) | 315 (22.61) | 2314 (70.89) | 7022 (99.31) |
| Current drinker, % | 3323 (59.81) | 1294 (33.04) | 290 (20.82) | 1995 (61.12) | 5615 (79.41) |
| Current smoker, % | 602 (10.84) | 1143 (29.19) | 311 (22.33) | 461 (14.12) | 68 (0.96) |
| White, % | 4029 (72.52) | NA | NA | 3189 (97.70) | NA |
| Urban, % | NA | 597 (15.25) | 70 (5.03) | NA | NA |
| Exercise, % | 2799 (50.38) | 1158 (29.57) | 247 (17.73) | 2927 (89.68) | 6747 (95.42) |
| Diabetes, % | 1051 (18.92) | 185 (4.72) | 24 (1.72) | 93 (2.85) | 722 (10.21) |
| Hypertension, % | 839 (15.10) | 818 (20.89) | 332 (23.83) | 833 (25.52) | 2796 (39.54) |
| Antidiabetic medication, % | 880 (15.84) | 123 (3.14) | 9 (0.65) | 25 (0.77) | 641 (9.07) |
| Antihypertensive medication, % | 2718 (48.92) | 611 (15.60) | 83 (5.96) | 545 (16.70) | 2653 (37.52) |

Abbreviations: HRS: Health and Retirement Study; ELSA: English Longitudinal Study of Ageing; CHARLS: China Health and Retirement Longitudinal Study; CLHLS: Chinese Longitudinal Healthy Longevity Survey; SHARE: Survey of Health, Ageing and Retirement in Europe; SD: Standard deviation; Continuous variables were reported as mean (SD), while categorical variables were given as percentages (n [%]).

| **Supplementary Table 2. The calculation formulas for the relevant indicators.** | | | |
| --- | --- | --- | --- |
| 1 | $\text{TC/HDLC}\text{=}\frac{\text{TC (mg/dL)}}{\text{HDLC (mg/dL)}}$ | 15 | $\text{LDLC/HDLC}\text{=}\frac{\text{LDLC (mg/dL)}}{\text{HDLC (mg/dL)}}$ |
| 2 | $\text{TG/HDLC}\text{=}\frac{\text{TG (mg/dL)}}{\text{HDLC(mg/dL)}}$ | 16 | $\text{WHtR=}\frac{\text{WC (cm)}}{\text{height (cm)}}$ |
| 3 | $\text{RC=TC (mg/dL)-LDL(mg/dL)-HDL(mg/dL)}$ | 17 | $\text{ABSI = }\frac{\text{WC (cm)}}{\text{BMI}^{\text{2/3}}\text{×}\text{height}^{\text{1/2}}\text{ (cm)}}$ |
| 4 | $\text{WW}\text{I}\text{= }\left( \frac{\text{WC (cm)}}{\sqrt{\text{W}\text{eight (kg)}}} \right)$ | 18 | $\text{WHR}\text{=}\frac{\text{WC}\text{ (cm)}}{\text{HC}\text{(cm)}}$ |
| 5 | $\text{SIRI}\text{=}\frac{\text{PAMON (\%)×PANEU (\%)}}{\text{PALYM (\%)}}$ | 19 | $\text{AISI=}\frac{\text{PANEU (\%)×PAMON (\%)×PPLT (\%)}}{\text{PALYM (\%)}}$ |
| 6 | $\text{NHR}\text{=}\frac{\text{PANEU (\%)}}{\text{HDL}}$ | 20 | $\text{SII=}\frac{\text{PPLT (\%)×PANEU (\%)}}{\text{PALYM (\%)}}$ |
| 7 | $\text{GTI=}\frac{\text{FPG}\text{ (mg/dL)}}{\text{TG}\text{ (mg/dL)}}$ | 21 | $\text{AIP=}\ln\left( \frac{\text{TG (mg/dL)}}{\text{HDL(mg/dL)}} \right)$ |
| 8 | $\text{CRP/ALB}\text{=}\frac{\text{C}\text{RP}}{\text{ALB}\text{ }}$ | 22 | $\text{TyG=}\ln\left[ \frac{\text{TG}\text{ (mg/dL)×FPG (mg/dL)}}{\text{2}} \right]$ |
| 9 | CTI = 0.412 $\text{×}$ ln(CRP) + TyG | 23 | TyG-WC = TyG $\text{×}$ WC |
| 10 | $\text{TyG}$-BMI = TyG $\text{×}$ BMI | 24 | TyG-CRP = TyG $\text{×}$ CRP |
| 11 | TyG-WBC = TyG $\text{×}$ WBC | 25 | TyG-WHtR = TyG $\text{×}$ WHtR |
| 12 | TyG-ABSI = TyG $\text{×}$ ABSI | 26 | TyG-WWI = TyG $\text{×}$ WWI |
| 13 | $\text{TyG}\text{-}\text{AIP}\text{ }\text{=}\text{ }\text{TyG}\text{ }\text{×}\text{ }\text{AIP}$ | 27 | $\text{eGFR}\text{ }\text{=}\text{ }\text{142×}\min_{} \left( \frac{\text{Scr}}{\text{κ}}\text{,1} \right)^{\text{α}}\text{×}\max_{} \left( \frac{\text{Scr}}{\text{κ}}\text{,1} \right)^{\text{-1.200}}\text{×0.993}\text{8}^{\text{Age}}\text{×1.012[if}\text{ }\text{female]}$ |
| 14 | $\text{BMI}\text{ }\text{=}\text{ }\frac{\text{Weight(kg)}}{\text{Height(m)}^{\text{2}}}$ | 28 | $\text{eGFR}\text{-}\text{CysC=133×}\min_{} \left( \frac{\text{Scys}}{\text{0.8}}\text{,1} \right)^{\text{-0.499}}\text{×}\max_{} \left( \frac{\text{Scys}}{\text{0.8}}\text{,1} \right)^{\text{-1.328}}\text{×0.996}\text{2}^{\text{Age}}\text{×0.932[if}\text{ }\text{female]}$ |
| Abbreviations: ABSI: A body shape index; AIP: Atherogenic index of plasma; AISI: Aggregate index of systemic inflammation; ALB: Serum albumin; BMI: Body mass index; CRP: C-reactive protein; CRP/ALB: Ratio of C-reactive protein to serum albumin; CTI: C-reactive protein–triglyceride-glucose index; CysC (or Scys): Cystatin C; eGFR-Cr: Estimated glomerular filtration rate based on serum creatinine; eGFR-CysC: Estimated glomerular filtration rate based on serum cystatin C; FPG: Fasting plasma glucose; GTI: Glucose-triglyceride index; HC: Hip circumference; HDL(or HDLC): High-density lipoprotein cholesterol; LDL(or LDLC): Low-density lipoprotein cholesterol; LDL/HDL: Ratio of low-density lipoprotein cholesterol to high-density lipoprotein cholesterol; NHR: Neutrophil to high-density lipoprotein cholesterol ratio; PALYM: Lymphocyte percentage; PAMON: Monocyte percentage; PANEU: Neutrophil percentage; PPLT: Platelet count; RC: Remnant cholesterol; Scr: Serum creatinine; SII: Systemic immune-inflammation index; SIRI: Systemic inflammation response index; TC: Total cholesterol; TC/HDL: Ratio of total cholesterol to high-density lipoprotein cholesterol; TG: Triglycerides; TG/HDL: Ratio of triglycerides to high-density lipoprotein cholesterol; TyG: Triglyceride-glucose index; TyG-ABSI: TyG-a body shape index; TyG-AIP: TyG-atherogenic index of plasma; TyG-BMI: TyG-body mass index; TyG-CRP: TyG-C-reactive protein; TyG-WBC: TyG-white blood cell count; TyG-WC: TyG-waist circumference; TyG-WHtR: TyG-waist-to-height ratio; TyG-WWI: TyG-weight-adjusted waist index; WBC: White blood cell count; WC: Waist circumference; WHR: Waist-to-hip ratio; WHtR: Waist-to-height ratio; WWI: Weight-adjusted waist index.  Note for eGFR equations: $\text{κ=0.7}$ for females and 0.9 for males; $\text{α}$= - 0.241 for females and - 0.302 for males; min indicates the minimum of $\text{Scr/κ}$ (or $\text{Scys/0.8}$) and $\text{1}$, and max indicates the maximum of $\text{Scr/κ}$ (or$\text{ }\text{Scys/0.8}$) and $\text{1}$. | | | |

**Supplementary Table 3. Availability of biomarkers and composite indices across the five prospective cohorts.**

| **Biomarker** | **HRS..Wave.13.** | **CHARLS..Wave.1.** | **CLHLS..Wave.1.** | **ELSA..Wave.1.** | **SHARE..Wave.6.** | **N.studies** |
| --- | --- | --- | --- | --- | --- | --- |
| LDL | √ | √ | √ | √ | √ | 5 |
| TG | √ | √ | √ | √ | √ | 5 |
| TC | √ | √ | √ | √ | √ | 5 |
| HDL | √ | √ | √ | √ | √ | 5 |
| TC/HDL | √ | √ | √ | √ | √ | 5 |
| LDL/HDL | √ | √ | √ | √ | √ | 5 |
| TG/HDL | √ | √ | √ | √ | √ | 5 |
| RC | √ | √ | √ | √ | √ | 5 |
| CRP | √ | √ | √ | √ | √ | 5 |
| WC | √ | √ | √ | √ |  | 4 |
| TyG-ABSI | √ | √ | √ | √ |  | 4 |
| TyG-WWI | √ | √ | √ | √ |  | 4 |
| WHtR | √ | √ | √ | √ |  | 4 |
| WBC | √ | √ | √ | √ |  | 4 |
| GTI | √ | √ | √ | √ |  | 4 |
| FPG | √ | √ | √ | √ |  | 4 |
| TyG | √ | √ | √ | √ |  | 4 |
| TyG-BMI | √ | √ | √ | √ |  | 4 |
| TyG-WC | √ | √ | √ | √ |  | 4 |
| TyG-CRP | √ | √ | √ | √ |  | 4 |
| TyG-WBC | √ | √ | √ | √ |  | 4 |
| TyG-WHtR | √ | √ | √ | √ |  | 4 |
| CTI | √ | √ | √ | √ |  | 4 |
| CysC | √ | √ |  |  | √ | 3 |
| AIP | √ | √ | √ | √ | √ | 5 |
| HbA1c |  | √ |  | √ | √ | 3 |
| TyG-AIP | √ | √ | √ |  |  | 3 |
| eGFR | √ | √ |  |  |  | 2 |
| UA |  | √ | √ |  |  | 2 |
| eGFR-CysC | √ |  |  |  |  | 1 |
| MON | √ |  |  |  |  | 1 |
| IL-6 | √ |  |  |  |  | 1 |
| IL-10 | √ |  |  |  |  | 1 |
| SIRI | √ |  |  |  |  | 1 |
| AISI | √ |  |  |  |  | 1 |
| SII | √ |  |  |  |  | 1 |
| NHR | √ |  |  |  |  | 1 |
| sTNFR | √ |  |  |  |  | 1 |
| CRP/ALB |  |  | √ |  |  | 1 |
| HC |  |  |  | √ |  | 1 |
| WHR |  |  |  | √ |  | 1 |

Abbreviations: TG: Triglycerides; LDL: Low-density lipoprotein cholesterol; TC/HDL: Ratio of total cholesterol to high-density lipoprotein cholesterol; LDL/HDL: Ratio of low-density lipoprotein cholesterol to high-density lipoprotein cholesterol; TG/HDL: Ratio of triglycerides to high-density lipoprotein cholesterol; AIP: Atherogenic index of plasma; FPG: Fasting plasma glucose; CRP: C-reactive protein; WBC: White blood cell count; eGFR: Estimated glomerular filtration rate; CysC: Cystatin C; TyG-BMI: Triglyceride-glucose–body mass index; TyG-WC: Triglyceride-glucose–waist circumference; TyG-CRP: Triglyceride-glucose–C-reactive protein; TyG-AIP: Triglyceride-glucose–atherogenic index of plasma; TyG-WBC: Triglyceride-glucose–white blood cell count; TyG: Triglyceride-glucose index; RC: Remnant cholesterol; WC: Waist circumference; WHtR: Waist-to-height ratio; TyG-WHtR: Triglyceride-glucose–waist-to-height ratio; TyG-ABSI: Triglyceride-glucose–a body shape index; TyG-WWI: Triglyceride-glucose–weight-adjusted waist index; CTI: C-reactive protein–triglyceride-glucose index; GTI: Glucose-to-triglyceride index; HbA1c: Glycated hemoglobin; UA: Uric acid; eGFR-CysC: Estimated glomerular filtration rate based on serum cystatin C; MON: Monocyte count; IL-6: Interleukin-6; IL-10: Interleukin-10; SIRI: Systemic inflammation response index; AISI: Aggregate index of systemic inflammation; SII: Systemic immune-inflammation index; NHR: Neutrophil-to-high-density lipoprotein cholesterol ratio; sTNFR: Soluble tumor necrosis factor receptor; CRP/ALB: Ratio of C-reactive protein to serum albumin; HC: Hip circumference; WHR: Waist-to-hip ratio. TC: Total cholesterol; HDL: High-density lipoprotein cholesterol; HRS: Health and Retirement Study; CHARLS: China Health and Retirement Longitudinal Study; CLHLS: Chinese Longitudinal Healthy Longevity Survey; ELSA: English Longitudinal Study of Ageing; SHARE: Survey of Health, Ageing and Retirement in Europe.

TC and HDL were included in the baseline Framingham risk model; the remaining 39 biomarkers/indices were evaluated for incremental predictive value.

**Supplementary Table 4. Longitudinal associations between biomarkers and incident cardiovascular disease across five prospective cohorts (Cox proportional hazards models).**

| **Indicator** | **HRS** | | **CHARLS** | | **CLHLS** | | **ELSA** | | **SHARE** | |
| --- | --- | --- | --- | --- | --- | --- | --- | --- | --- | --- |
|  | **HR (95% CI)** | **P-value** | **HR (95% CI)** | **P-value** | **HR (95% CI)** | **P-value** | **HR (95% CI)** | **P-value** | **HR (95% CI)** | **P-value** |
| LDL | 1.0028 (0.9963, 1.0095) | 0.397 | 1.0023 (0.9989, 1.0057) | 0.177 | 1.0825 (0.5946, 1.9707) | 0.795 | 0.8387 (0.7162, 0.9821) | 0.029 | 0.9997 (0.9984, 1.0011) | 0.702 |
| TG | 0.9994 (0.9980, 1.0007) | 0.355 | 0.9994 (0.9985, 1.0003) | 0.175 | 0.9468 (0.7128, 1.2576) | 0.706 | 1.0024 (0.9219, 1.0900) | 0.955 | 1.0001 (0.9995, 1.0007) | 0.702 |
| TC/HDL | 1.1310 (0.9216, 1.3881) | 0.239 | 1.0452 (0.9263, 1.1794) | 0.473 | 1.1927 (0.7570, 1.8791) | 0.447 | 1.1258 (0.8765, 1.4460) | 0.354 | 1.1027 (0.8069, 1.5071) | 0.539 |
| LDL/HDL | 1.2112 (0.9483, 1.5469) | 0.125 | 1.1659 (1.0160, 1.3378) | 0.029 | 1.2363 (0.7414, 2.0615) | 0.416 | 0.8277 (0.6753, 1.0145) | 0.069 | 0.9977 (0.8848, 1.1249) | 0.970 |
| TG/HDL | 0.9894 (0.9387, 1.0429) | 0.693 | 0.9906 (0.9678, 1.0140) | 0.428 | 0.9577 (0.7555, 1.2141) | 0.721 | 1.0153 (0.9239, 1.1158) | 0.752 | 1.0075 (0.9542, 1.0638) | 0.787 |
| RC | 0.9972 (0.9906, 1.0037) | 0.397 | 0.9977 (0.9943, 1.0011) | 0.177 | 0.9238 (0.5074, 1.6818) | 0.795 | 1.1923 (1.0182, 1.3962) | 0.029 | 1.0003 (0.9989, 1.0016) | 0.702 |
| CRP | 1.0113 (0.9943, 1.0286) | 0.194 | 1.0036 (0.9899, 1.0175) | 0.611 | 1.0007 (0.9750, 1.0270) | 0.959 | 1.0230 (1.0101, 1.0361) | <0.001 | 1.0525 (1.0209, 1.0851) | 0.001 |
| WC | 1.0241 (1.0101, 1.0382) | <0.001 | 1.0137 (1.0064, 1.0212) | <0.001 | 1.0115 (0.9955, 1.0278) | 0.158 | 1.0072 (1.0010, 1.0135) | 0.023 |  |  |
| TyG-ABSI | 0.8713 (0.6573, 1.1549) | 0.338 | 1.0610 (0.9564, 1.1770) | 0.264 | 1.2907 (0.9372, 1.7776) | 0.118 | 1.0023 (0.9836, 1.0214) | 0.809 |  |  |
| TyG-WWI | 0.9943 (0.9748, 1.0142) | 0.572 | 1.0058 (0.9985, 1.0133) | 0.120 | 1.0193 (0.9952, 1.0439) | 0.118 | 1.0034 (0.9896, 1.0175) | 0.627 |  |  |
| WHtR | 1.0018 (0.9990, 1.0046) | 0.213 | 1.0191 (1.0076, 1.0307) | 0.001 | 1.0101 (0.9848, 1.0360) | 0.438 | 1.0120 (1.0018, 1.0223) | 0.022 |  |  |
| WBC | 1.0158 (0.9766, 1.0565) | 0.435 | 1.0478 (1.0082, 1.0890) | 0.018 | 0.9289 (0.8404, 1.0268) | 0.149 | 1.0124 (0.9727, 1.0537) | 0.547 |  |  |
| GTI | 1.1042 (0.9248, 1.3185) | 0.273 | 0.9826 (0.8526, 1.1325) | 0.809 | 1.0230 (0.9798, 1.0681) | 0.302 | 1.0039 (0.9576, 1.0524) | 0.872 |  |  |
| FPG | 0.9991 (0.9965, 1.0016) | 0.480 | 1.0006 (0.9985, 1.0026) | 0.591 | 1.0920 (1.0162, 1.1735) | 0.017 | 1.0347 (0.9463, 1.1313) | 0.454 |  |  |
| TyG | 0.8569 (0.7300, 1.0058) | 0.059 | 0.9800 (0.8572, 1.1203) | 0.767 | 1.2602 (0.9617, 1.6515) | 0.094 | 1.0425 (0.8901, 1.2211) | 0.605 |  |  |
| TyG-BMI | 1.0018 (1.0004, 1.0032) | 0.009 | 1.0024 (1.0003, 1.0044) | 0.023 | 1.0111 (0.9999, 1.0226) | 0.053 | 1.0038 (0.9991, 1.0084) | 0.111 |  |  |
| TyG-WC | 1.0017 (1.0002, 1.0031) | 0.021 | 1.0010 (1.0004, 1.0017) | 0.002 | 1.0030 (1.0000, 1.0060) | 0.051 | 1.0008 (0.9994, 1.0022) | 0.283 |  |  |
| TyG-CRP | 1.0012 (0.9993, 1.0031) | 0.224 | 1.0004 (0.9988, 1.0020) | 0.609 | 1.0201 (0.9936, 1.0474) | 0.138 | 1.0187 (1.0094, 1.0281) | <0.001 |  |  |
| TyG-WBC | 1.0009 (0.9966, 1.0052) | 0.680 | 1.0048 (1.0005, 1.0091) | 0.027 | 1.0257 (0.9848, 1.0682) | 0.222 | 1.0061 (0.9888, 1.0237) | 0.490 |  |  |
| TyG-WHtR | 1.0152 (0.9792, 1.0525) | 0.412 | 1.1577 (1.0376, 1.2916) | 0.009 | 1.5453 (0.9421, 2.5346) | 0.085 | 1.1418 (0.8977, 1.4523) | 0.280 |  |  |
| CTI | 0.9714 (0.8635, 1.0927) | 0.629 | 1.0305 (0.9290, 1.1432) | 0.570 | 1.1613 (0.9587, 1.4068) | 0.126 | 1.1245 (1.0063, 1.2567) | 0.038 |  |  |
| CysC | 1.9020 (1.4970, 2.4167) | <0.001 | 1.1701 (0.8305, 1.6487) | 0.369 |  |  |  |  | 1.6159 (1.2504, 2.0883) | <0.001 |
| AIP | 0.8604 (0.7103, 1.0422) | 0.124 | 0.9772 (0.8362, 1.1421) | 0.772 | 1.0243 (0.7254, 1.4465) | 0.892 | 1.0448 (0.8811, 1.2389) | 0.614 | 1.0525 (0.9080, 1.2200) | 0.497 |
| HbA1c |  |  | 1.0548 (0.9678, 1.1496) | 0.225 |  |  | 1.0017 (0.9936, 1.0100) | 0.676 | 1.0428 (1.0147, 1.0717) | 0.003 |
| TyG-AIP | 0.9864 (0.9675, 1.0057) | 0.166 | 0.9963 (0.9816, 1.0112) | 0.626 | 0.9074 (0.7100, 1.1595) | 0.437 |  |  |  |  |
| eGFR | 0.9939 (0.9895, 0.9983) | 0.007 | 1.0019 (0.9959, 1.0079) | 0.537 |  |  |  |  |  |  |
| UA |  |  | 0.9789 (0.9206, 1.0409) | 0.496 | 0.9993 (0.9976, 1.0011) | 0.451 |  |  |  |  |
| eGFR-CysC | 0.3167 (0.2074, 0.4838) | <0.001 |  |  |  |  |  |  |  |  |
| MON | 1.4607 (0.9885, 2.1584) | 0.057 |  |  |  |  |  |  |  |  |
| IL-6 | 1.0088 (0.9953, 1.0226) | 0.203 |  |  |  |  |  |  |  |  |
| IL-10 | 1.0899 (1.0409, 1.1411) | <0.001 |  |  |  |  |  |  |  |  |
| SIRI | 1.1031 (1.0268, 1.1850) | 0.007 |  |  |  |  |  |  |  |  |
| AISI | 1.0002 (1.0000, 1.0005) | 0.038 |  |  |  |  |  |  |  |  |
| SII | 1.0002 (1.0000, 1.0004) | 0.099 |  |  |  |  |  |  |  |  |
| NHR | 1.2456 (0.9759, 1.5899) | 0.078 |  |  |  |  |  |  |  |  |
| sTNFR | 1.0001 (1.0000, 1.0001) | <0.001 |  |  |  |  |  |  |  |  |
| CRP/ALB |  |  |  |  | 1.0493 (0.4026, 2.7345) | 0.922 |  |  |  |  |
| HC |  |  |  |  |  |  | 1.0077 (1.0003, 1.0153) | 0.042 |  |  |
| WHR |  |  |  |  |  |  | 1.0078 (0.9962, 1.0196) | 0.189 |  |  |

Abbreviations: TG: Triglycerides; LDL: Low-density lipoprotein cholesterol; TC/HDL: Ratio of total cholesterol to high-density lipoprotein cholesterol; LDL/HDL: Ratio of low-density lipoprotein cholesterol to high-density lipoprotein cholesterol; TG/HDL: Ratio of triglycerides to high-density lipoprotein cholesterol; AIP: Atherogenic index of plasma; FPG: Fasting plasma glucose; CRP: C-reactive protein; WBC: White blood cell count; eGFR: Estimated glomerular filtration rate; CysC: Cystatin C; TyG-BMI: Triglyceride-glucose–body mass index; TyG-WC: Triglyceride-glucose–waist circumference; TyG-CRP: Triglyceride-glucose–C-reactive protein; TyG-AIP: Triglyceride-glucose–atherogenic index of plasma; TyG-WBC: Triglyceride-glucose–white blood cell count; TyG: Triglyceride-glucose index; RC: Remnant cholesterol; WC: Waist circumference; WHtR: Waist-to-height ratio; TyG-WHtR: Triglyceride-glucose–waist-to-height ratio; TyG-ABSI: Triglyceride-glucose–a body shape index; TyG-WWI: Triglyceride-glucose–weight-adjusted waist index; CTI: C-reactive protein–triglyceride-glucose index; GTI: Glucose-to-triglyceride index; HbA1c: Glycated hemoglobin; UA: Uric acid; eGFR-CysC: Estimated glomerular filtration rate based on serum cystatin C; MON: Monocyte count; IL-6: Interleukin-6; IL-10: Interleukin-10; SIRI: Systemic inflammation response index; AISI: Aggregate index of systemic inflammation; SII: Systemic immune-inflammation index; NHR: Neutrophil-to-high-density lipoprotein cholesterol ratio; sTNFR: Soluble tumor necrosis factor receptor; CRP/ALB: Ratio of C-reactive protein to serum albumin; HC: Hip circumference; WHR: Waist-to-hip ratio.

HR: Hazard ratio; CI: Confidence interval; C-index: Harrell's concordance index; ΔC-index: Change in Harrell's concordance index; NRI: Net reclassification improvement; IDI: Integrated discrimination improvement; I²: Heterogeneity statistic. Pooled estimates were derived from random-effects models.

Adjusted for age, sex, smoking, total cholesterol, antihypertensive medication, high-density lipoprotein cholesterol, and diabetes.

**Supplementary Table 5. Evaluation of predictive discrimination of biomarkers for incident cardiovascular disease using Harrell's concordance index.**

| **Indicator** | **HRS** | | **CHARLS** | | **CLHLS** | | **ELSA** | | **SHARE** | |
| --- | --- | --- | --- | --- | --- | --- | --- | --- | --- | --- |
|  | **C-index (95% CI)** | **P-value** | **C-index (95% CI)** | **P-value** | **C-index (95% CI)** | **P-value** | **C-index (95% CI)** | **P-value** | **C-index (95% CI)** | **P-value** |
| Base model | 0.6312 (0.6124, 0.6500) | <0.001 | 0.6225 (0.6029, 0.6420) | <0.001 | 0.6339 (0.5908, 0.6771) | <0.001 | 0.6440 (0.6246, 0.6635) | <0.001 | 0.6830 (0.6683, 0.6978) | <0.001 |
| LDL | 0.6312 (0.6125, 0.6500) | 0.953 | 0.6230 (0.6034, 0.6426) | 0.623 | 0.6330 (0.5899, 0.6761) | 0.522 | 0.6469 (0.6276, 0.6662) | 0.080 | 0.6829 (0.6682, 0.6977) | 0.642 |
| TG | 0.6312 (0.6125, 0.6500) | 0.941 | 0.6229 (0.6033, 0.6425) | 0.715 | 0.6332 (0.5902, 0.6762) | 0.687 | 0.6441 (0.6246, 0.6635) | 0.582 | 0.6829 (0.6682, 0.6977) | 0.642 |
| TC/HDL | 0.6321 (0.6133, 0.6508) | 0.309 | 0.6229 (0.6033, 0.6424) | 0.504 | 0.6347 (0.5916, 0.6779) | 0.818 | 0.6446 (0.6252, 0.6641) | 0.371 | 0.6829 (0.6682, 0.6977) | 0.740 |
| LDL/HDL | 0.6321 (0.6134, 0.6508) | 0.427 | 0.6241 (0.6045, 0.6437) | 0.363 | 0.6334 (0.5903, 0.6766) | 0.897 | 0.6461 (0.6267, 0.6655) | 0.150 | 0.6830 (0.6683, 0.6978) | 0.779 |
| TG/HDL | 0.6310 (0.6123, 0.6498) | 0.645 | 0.6227 (0.6031, 0.6422) | 0.766 | 0.6328 (0.5896, 0.6760) | 0.597 | 0.6442 (0.6248, 0.6637) | 0.409 | 0.6830 (0.6682, 0.6977) | 0.635 |
| RC | 0.6312 (0.6125, 0.6500) | 0.953 | 0.6230 (0.6034, 0.6426) | 0.623 | 0.6330 (0.5899, 0.6761) | 0.522 | 0.6469 (0.6276, 0.6662) | 0.080 | 0.6829 (0.6682, 0.6977) | 0.642 |
| CRP | 0.6315 (0.6128, 0.6503) | 0.718 | 0.6227 (0.6032, 0.6423) | 0.564 | 0.6340 (0.5908, 0.6771) | 0.892 | 0.6479 (0.6285, 0.6672) | 0.074 | 0.6842 (0.6694, 0.6989) | 0.306 |
| WC | 0.6338 (0.6151, 0.6526) | 0.314 | 0.6266 (0.6071, 0.6461) | 0.254 | 0.6404 (0.5974, 0.6835) | 0.310 | 0.6462 (0.6269, 0.6655) | 0.219 |  |  |
| TyG-ABSI | 0.6315 (0.6127, 0.6502) | 0.718 | 0.6235 (0.6040, 0.6430) | 0.310 | 0.6382 (0.5947, 0.6816) | 0.518 | 0.6441 (0.6247, 0.6636) | 0.509 |  |  |
| TyG-WWI | 0.6312 (0.6124, 0.6500) | 0.981 | 0.6241 (0.6046, 0.6436) | 0.261 | 0.6383 (0.5948, 0.6818) | 0.498 | 0.6444 (0.6250, 0.6639) | 0.248 |  |  |
| WHtR | 0.6318 (0.6130, 0.6506) | 0.078 | 0.6260 (0.6065, 0.6456) | 0.265 | 0.6359 (0.5923, 0.6794) | 0.590 | 0.6461 (0.6268, 0.6654) | 0.251 |  |  |
| WBC | 0.6313 (0.6125, 0.6500) | 0.866 | 0.6247 (0.6052, 0.6441) | 0.328 | 0.6394 (0.5967, 0.6820) | 0.445 | 0.6440 (0.6246, 0.6635) | 0.973 |  |  |
| GTI | 0.6315 (0.6127, 0.6502) | 0.714 | 0.6225 (0.6029, 0.6420) | 0.923 | 0.6330 (0.5898, 0.6762) | 0.813 | 0.6439 (0.6245, 0.6634) | 0.488 |  |  |
| FPG | 0.6314 (0.6126, 0.6502) | 0.716 | 0.6230 (0.6035, 0.6426) | 0.261 | 0.6392 (0.5955, 0.6828) | 0.467 | 0.6445 (0.6250, 0.6640) | 0.338 |  |  |
| TyG | 0.6323 (0.6136, 0.6511) | 0.450 | 0.6224 (0.6028, 0.6420) | 0.890 | 0.6382 (0.5949, 0.6816) | 0.540 | 0.6445 (0.6250, 0.6639) | 0.257 |  |  |
| TyG-BMI | 0.6326 (0.6138, 0.6514) | 0.501 | 0.6241 (0.6046, 0.6436) | 0.455 | 0.6400 (0.5964, 0.6836) | 0.431 | 0.6462 (0.6269, 0.6655) | 0.071 |  |  |
| TyG-WC | 0.6324 (0.6136, 0.6511) | 0.510 | 0.6256 (0.6062, 0.6451) | 0.280 | 0.6408 (0.5972, 0.6844) | 0.385 | 0.6453 (0.6260, 0.6647) | 0.098 |  |  |
| TyG-CRP | 0.6315 (0.6127, 0.6503) | 0.717 | 0.6228 (0.6032, 0.6423) | 0.516 | 0.6342 (0.5905, 0.6779) | 0.941 | 0.6482 (0.6289, 0.6675) | 0.079 |  |  |
| TyG-WBC | 0.6312 (0.6124, 0.6500) | 0.989 | 0.6246 (0.6052, 0.6440) | 0.297 | 0.6375 (0.5940, 0.6811) | 0.425 | 0.6445 (0.6251, 0.6639) | 0.313 |  |  |
| TyG-WHtR | 0.6315 (0.6127, 0.6503) | 0.315 | 0.6254 (0.6059, 0.6449) | 0.245 | 0.6392 (0.5957, 0.6828) | 0.448 | 0.6453 (0.6260, 0.6647) | 0.107 |  |  |
| CTI | 0.6313 (0.6125, 0.6500) | 0.866 | 0.6230 (0.6035, 0.6426) | 0.312 | 0.6341 (0.5907, 0.6776) | 0.974 | 0.6464 (0.6271, 0.6656) | 0.132 |  |  |
| CysC | 0.6421 (0.6233, 0.6609) | 0.002 | 0.6226 (0.6031, 0.6422) | 0.819 |  |  |  |  | 0.6860 (0.6713, 0.7008) | 0.023 |
| AIP | 0.6316 (0.6129, 0.6504) | 0.718 | 0.6225 (0.6029, 0.6421) | 0.935 | 0.6342 (0.5910, 0.6773) | 0.680 | 0.6445 (0.6250, 0.6639) | 0.262 | 0.6829 (0.6681, 0.6976) | 0.647 |
| HbA1c |  |  | 0.6237 (0.6042, 0.6433) | 0.214 |  |  | 0.6442 (0.6248, 0.6636) | 0.556 | 0.6843 (0.6696, 0.6991) | 0.247 |
| TyG-AIP | 0.6314 (0.6127, 0.6502) | 0.819 | 0.6226 (0.6030, 0.6421) | 0.843 | 0.6336 (0.5903, 0.6770) | 0.946 |  |  |  |  |
| eGFR | 0.6335 (0.6147, 0.6523) | 0.271 | 0.6231 (0.6035, 0.6427) | 0.284 |  |  |  |  |  |  |
| UA |  |  | 0.6229 (0.6034, 0.6425) | 0.481 | 0.6331 (0.5898, 0.6764) | 0.782 |  |  |  |  |
| eGFR-CysC | 0.6425 (0.6238, 0.6612) | 0.003 |  |  |  |  |  |  |  |  |
| MON | 0.6326 (0.6139, 0.6514) | 0.309 |  |  |  |  |  |  |  |  |
| IL-6 | 0.6321 (0.6134, 0.6508) | 0.287 |  |  |  |  |  |  |  |  |
| IL-10 | 0.6352 (0.6165, 0.6539) | 0.111 |  |  |  |  |  |  |  |  |
| SIRI | 0.6338 (0.6151, 0.6525) | 0.106 |  |  |  |  |  |  |  |  |
| AISI | 0.6329 (0.6142, 0.6516) | 0.157 |  |  |  |  |  |  |  |  |
| SII | 0.6324 (0.6136, 0.6511) | 0.275 |  |  |  |  |  |  |  |  |
| NHR | 0.6326 (0.6139, 0.6513) | 0.293 |  |  |  |  |  |  |  |  |
| sTNFR | 0.6367 (0.6179, 0.6555) | <0.001 |  |  |  |  |  |  |  |  |
| CRP/ALB |  |  |  |  | 0.6338 (0.5906, 0.6770) | 0.811 |  |  |  |  |
| HC |  |  |  |  |  |  | 0.6458 (0.6265, 0.6652) | 0.234 |  |  |
| WHR |  |  |  |  |  |  | 0.6447 (0.6253, 0.6641) | 0.499 |  |  |

Abbreviations: TG: Triglycerides; LDL: Low-density lipoprotein cholesterol; TC/HDL: Ratio of total cholesterol to high-density lipoprotein cholesterol; LDL/HDL: Ratio of low-density lipoprotein cholesterol to high-density lipoprotein cholesterol; TG/HDL: Ratio of triglycerides to high-density lipoprotein cholesterol; AIP: Atherogenic index of plasma; FPG: Fasting plasma glucose; CRP: C-reactive protein; WBC: White blood cell count; eGFR: Estimated glomerular filtration rate; CysC: Cystatin C; TyG-BMI: Triglyceride-glucose–body mass index; TyG-WC: Triglyceride-glucose–waist circumference; TyG-CRP: Triglyceride-glucose–C-reactive protein; TyG-AIP: Triglyceride-glucose–atherogenic index of plasma; TyG-WBC: Triglyceride-glucose–white blood cell count; TyG: Triglyceride-glucose index; RC: Remnant cholesterol; WC: Waist circumference; WHtR: Waist-to-height ratio; TyG-WHtR: Triglyceride-glucose–waist-to-height ratio; TyG-ABSI: Triglyceride-glucose–a body shape index; TyG-WWI: Triglyceride-glucose–weight-adjusted waist index; CTI: C-reactive protein–triglyceride-glucose index; GTI: Glucose-to-triglyceride index; HbA1c: Glycated hemoglobin; UA: Uric acid; eGFR-CysC: Estimated glomerular filtration rate based on serum cystatin C; MON: Monocyte count; IL-6: Interleukin-6; IL-10: Interleukin-10; SIRI: Systemic inflammation response index; AISI: Aggregate index of systemic inflammation; SII: Systemic immune-inflammation index; NHR: Neutrophil-to-high-density lipoprotein cholesterol ratio; sTNFR: Soluble tumor necrosis factor receptor; CRP/ALB: Ratio of C-reactive protein to serum albumin; HC: Hip circumference; WHR: Waist-to-hip ratio.

HR: Hazard ratio; CI: Confidence interval; C-index: Harrell's concordance index; ΔC-index: Change in Harrell's concordance index; NRI: Net reclassification improvement; IDI: Integrated discrimination improvement; I²: Heterogeneity statistic. Pooled estimates were derived from random-effects models.

Adjusted for age, sex, smoking, total cholesterol, antihypertensive medication, high-density lipoprotein cholesterol, and diabetes.

**Supplementary Table 6. Evaluation of predictive performance of biomarkers for incident cardiovascular disease using net reclassification improvement and integrated discrimination improvement.**

| **Indicator** | **HRS** | | | | **CHARLS** | | | | **CLHLS** | | | | **ELSA** | | | | **SHARE** | | | |
| --- | --- | --- | --- | --- | --- | --- | --- | --- | --- | --- | --- | --- | --- | --- | --- | --- | --- | --- | --- | --- |
|  | **NRI (95% CI)** | **P** | **IDI (95% CI)** | **P** | **NRI (95% CI)** | **P** | **IDI (95% CI)** | **P** | **NRI (95% CI)** | **P** | **IDI (95% CI)** | **P** | **NRI (95% CI)** | **P** | **IDI (95% CI)** | **P** | **NRI (95% CI)** | **P** | **IDI (95% CI)** | **P** |
| LDL | 0.0425 (-0.0311, 0.1208) | 0.264 | 0.0001 (-0.0002, 0.0005) | 0.460 | 0.0762 (-0.0579, 0.1586) | 0.136 | 0.0005 (-0.0003, 0.0012) | 0.226 | 0.0301 (-0.1172, 0.2305) | 0.726 | 0.0001 (-0.0003, 0.0005) | 0.618 | 0.0420 (-0.0450, 0.1273) | 0.344 | 0.0014 (-0.0002, 0.0030) | 0.085 | 0.0362 (-0.0387, 0.0977) | 0.305 | -0.0000 (-0.0001, 0.0001) | 0.929 |
| TG | 0.0353 (-0.0301, 0.1126) | 0.318 | 0.0002 (-0.0002, 0.0006) | 0.387 | 0.0572 (-0.0320, 0.1383) | 0.180 | 0.0005 (-0.0002, 0.0012) | 0.187 | 0.0582 (-0.0939, 0.2374) | 0.481 | 0.0002 (-0.0004, 0.0007) | 0.553 | 0.0069 (-0.0415, 0.0958) | 0.849 | -0.0000 (-0.0002, 0.0001) | 0.807 | 0.0362 (-0.0387, 0.0977) | 0.305 | -0.0000 (-0.0001, 0.0001) | 0.929 |
| TC/HDL | 0.0541 (-0.0225, 0.1187) | 0.131 | 0.0001 (-0.0003, 0.0006) | 0.566 | -0.0074 (-0.0537, 0.0801) | 0.838 | 0.0002 (-0.0002, 0.0006) | 0.378 | 0.0809 (-0.1076, 0.2292) | 0.348 | 0.0004 (-0.0007, 0.0015) | 0.446 | 0.0099 (-0.0470, 0.0935) | 0.784 | 0.0005 (-0.0003, 0.0013) | 0.235 | -0.0130 (-0.0453, 0.0712) | 0.683 | 0.0001 (-0.0001, 0.0003) | 0.525 |
| LDL/HDL | 0.0476 (-0.0304, 0.1171) | 0.210 | 0.0003 (-0.0003, 0.0009) | 0.380 | 0.0757 (-0.0186, 0.1437) | 0.068 | 0.0014 (0.0001, 0.0026) | 0.032 | 0.1725 (-0.1978, 0.3345) | 0.232 | 0.0007 (-0.0004, 0.0019) | 0.227 | 0.0838 (-0.0491, 0.1662) | 0.110 | 0.0008 (-0.0004, 0.0020) | 0.200 | 0.0427 (-0.0567, 0.1058) | 0.361 | -0.0000 (-0.0000, 0.0000) | 0.780 |
| TG/HDL | 0.0048 (-0.0414, 0.0846) | 0.875 | 0.0000 (-0.0001, 0.0002) | 0.626 | 0.1136 (-0.1173, 0.1867) | 0.201 | 0.0002 (-0.0003, 0.0006) | 0.512 | 0.0451 (-0.0942, 0.2124) | 0.566 | 0.0002 (-0.0003, 0.0007) | 0.466 | -0.0081 (-0.0597, 0.1028) | 0.847 | 0.0000 (-0.0003, 0.0004) | 0.898 | 0.0271 (-0.0391, 0.0958) | 0.440 | -0.0000 (-0.0001, 0.0001) | 0.972 |
| RC | 0.0425 (-0.0311, 0.1208) | 0.264 | 0.0001 (-0.0002, 0.0005) | 0.460 | 0.0762 (-0.0579, 0.1586) | 0.136 | 0.0005 (-0.0003, 0.0012) | 0.226 | 0.0301 (-0.1172, 0.2305) | 0.726 | 0.0001 (-0.0003, 0.0005) | 0.618 | 0.0420 (-0.0450, 0.1273) | 0.344 | 0.0014 (-0.0002, 0.0030) | 0.085 | 0.0362 (-0.0387, 0.0977) | 0.305 | -0.0000 (-0.0001, 0.0001) | 0.929 |
| CRP | -0.0020 (-0.0482, 0.0768) | 0.952 | 0.0003 (-0.0003, 0.0008) | 0.331 | 0.0388 (-0.0684, 0.1164) | 0.407 | 0.0001 (-0.0002, 0.0004) | 0.715 | -0.0003 (-0.0862, 0.1676) | 0.996 | -0.0000 (-0.0001, 0.0001) | 0.792 | 0.0912 (0.0182, 0.1646) | 0.020 | 0.0034 (0.0009, 0.0058) | 0.007 | 0.1021 (0.0480, 0.1624) | <0.001 | 0.0019 (0.0006, 0.0031) | 0.004 |
| WC | 0.0992 (0.0253, 0.1689) | 0.006 | 0.0021 (0.0007, 0.0035) | 0.003 | 0.1674 (0.0870, 0.2413) | <0.001 | 0.0034 (0.0014, 0.0054) | <0.001 | 0.1009 (-0.0491, 0.2882) | 0.226 | 0.0014 (-0.0010, 0.0038) | 0.263 | 0.0825 (0.0065, 0.1695) | 0.046 | 0.0017 (0.0000, 0.0034) | 0.045 |  |  |  |  |
| TyG-ABSI | 0.0181 (-0.0324, 0.0957) | 0.587 | 0.0002 (-0.0002, 0.0006) | 0.264 | 0.0455 (-0.0200, 0.1267) | 0.249 | 0.0003 (-0.0003, 0.0010) | 0.309 | 0.1277 (-0.0409, 0.3162) | 0.155 | 0.0021 (-0.0005, 0.0047) | 0.110 | 0.0650 (-0.0560, 0.1441) | 0.222 | -0.0000 (-0.0003, 0.0003) | 0.944 |  |  |  |  |
| TyG-WWI | -0.0160 (-0.0500, 0.0832) | 0.650 | 0.0001 (-0.0001, 0.0003) | 0.431 | 0.0480 (-0.0165, 0.1266) | 0.202 | 0.0007 (-0.0002, 0.0016) | 0.132 | 0.1408 (-0.0390, 0.3139) | 0.120 | 0.0021 (-0.0005, 0.0047) | 0.111 | 0.0340 (-0.0384, 0.1275) | 0.428 | 0.0000 (-0.0004, 0.0005) | 0.876 |  |  |  |  |
| WHtR | 0.0460 (-0.0177, 0.1435) | 0.257 | 0.0002 (-0.0001, 0.0005) | 0.239 | 0.1425 (0.0546, 0.2146) | <0.001 | 0.0029 (0.0010, 0.0047) | 0.002 | 0.0891 (-0.0936, 0.2770) | 0.337 | 0.0005 (-0.0007, 0.0017) | 0.398 | 0.0946 (0.0018, 0.1712) | 0.029 | 0.0016 (-0.0000, 0.0032) | 0.056 |  |  |  |  |
| WBC | 0.0420 (-0.0332, 0.1235) | 0.307 | 0.0001 (-0.0002, 0.0004) | 0.515 | 0.1033 (0.0114, 0.1741) | 0.012 | 0.0013 (-0.0000, 0.0025) | 0.052 | 0.1557 (-0.0553, 0.3323) | 0.098 | 0.0018 (-0.0007, 0.0043) | 0.166 | 0.0274 (-0.0448, 0.1146) | 0.501 | 0.0001 (-0.0002, 0.0003) | 0.725 |  |  |  |  |
| GTI | 0.0439 (-0.0261, 0.1198) | 0.235 | 0.0002 (-0.0003, 0.0006) | 0.498 | -0.0331 (-0.0513, 0.1053) | 0.414 | 0.0000 (-0.0000, 0.0000) | 0.990 | 0.0343 (-0.0813, 0.2452) | 0.676 | 0.0009 (-0.0007, 0.0026) | 0.278 | 0.0339 (-0.0481, 0.1124) | 0.404 | -0.0000 (-0.0000, 0.0000) | 0.546 |  |  |  |  |
| FPG | 0.0242 (-0.0383, 0.0996) | 0.497 | 0.0002 (-0.0002, 0.0005) | 0.312 | -0.0399 (-0.0917, 0.1126) | 0.461 | 0.0002 (-0.0003, 0.0008) | 0.441 | 0.1882 (0.0125, 0.3769) | 0.037 | 0.0049 (0.0003, 0.0095) | 0.037 | 0.0542 (-0.0458, 0.1428) | 0.257 | 0.0002 (-0.0003, 0.0008) | 0.427 |  |  |  |  |
| TyG | 0.0404 (-0.0156, 0.1188) | 0.249 | 0.0008 (-0.0000, 0.0016) | 0.052 | 0.0144 (-0.0371, 0.0952) | 0.680 | 0.0000 (-0.0001, 0.0001) | 0.770 | 0.1313 (-0.0403, 0.3076) | 0.139 | 0.0025 (-0.0004, 0.0053) | 0.091 | 0.0390 (-0.0394, 0.1327) | 0.389 | 0.0000 (-0.0004, 0.0005) | 0.864 |  |  |  |  |
| TyG-BMI | 0.0423 (-0.0245, 0.1210) | 0.249 | 0.0012 (0.0001, 0.0022) | 0.028 | 0.1108 (0.0169, 0.1840) | 0.009 | 0.0014 (0.0001, 0.0027) | 0.033 | 0.1120 (-0.0511, 0.2879) | 0.195 | 0.0033 (-0.0002, 0.0068) | 0.064 | 0.0714 (-0.0134, 0.1566) | 0.106 | 0.0008 (-0.0005, 0.0020) | 0.226 |  |  |  |  |
| TyG-WC | 0.0546 (-0.0102, 0.1337) | 0.127 | 0.0009 (-0.0000, 0.0018) | 0.056 | 0.1298 (0.0546, 0.2072) | <0.001 | 0.0024 (0.0007, 0.0041) | 0.006 | 0.1705 (-0.0092, 0.3557) | 0.065 | 0.0032 (-0.0002, 0.0066) | 0.064 | 0.0717 (-0.0252, 0.1469) | 0.104 | 0.0003 (-0.0005, 0.0012) | 0.454 |  |  |  |  |
| TyG-CRP | -0.0173 (-0.0611, 0.0715) | 0.622 | 0.0002 (-0.0003, 0.0007) | 0.374 | 0.0542 (-0.0619, 0.1157) | 0.230 | 0.0001 (-0.0003, 0.0004) | 0.726 | 0.0133 (-0.1074, 0.2059) | 0.862 | 0.0016 (-0.0015, 0.0048) | 0.300 | 0.0747 (0.0003, 0.1593) | 0.067 | 0.0040 (0.0012, 0.0068) | 0.005 |  |  |  |  |
| TyG-WBC | 0.0745 (-0.0648, 0.1381) | 0.206 | 0.0000 (-0.0002, 0.0002) | 0.792 | 0.0707 (-0.0024, 0.1422) | 0.062 | 0.0011 (-0.0001, 0.0024) | 0.068 | 0.0829 (-0.0531, 0.2769) | 0.334 | 0.0012 (-0.0008, 0.0032) | 0.252 | 0.0421 (-0.0361, 0.1261) | 0.314 | 0.0001 (-0.0004, 0.0005) | 0.792 |  |  |  |  |
| TyG-WHtR | 0.0393 (-0.0270, 0.1113) | 0.276 | 0.0001 (-0.0001, 0.0003) | 0.562 | 0.0966 (0.0271, 0.1797) | 0.015 | 0.0019 (0.0004, 0.0035) | 0.013 | 0.1221 (-0.0384, 0.3151) | 0.164 | 0.0026 (-0.0004, 0.0055) | 0.089 | 0.0548 (-0.0320, 0.1455) | 0.214 | 0.0003 (-0.0006, 0.0012) | 0.471 |  |  |  |  |
| CTI | 0.0075 (-0.0358, 0.0829) | 0.805 | 0.0001 (-0.0001, 0.0003) | 0.442 | 0.0329 (-0.0280, 0.1143) | 0.367 | 0.0001 (-0.0003, 0.0005) | 0.670 | 0.1627 (-0.0477, 0.3211) | 0.079 | 0.0019 (-0.0007, 0.0044) | 0.149 | 0.0536 (-0.0140, 0.1363) | 0.185 | 0.0011 (-0.0003, 0.0026) | 0.126 |  |  |  |  |
| CysC | 0.1349 (0.0587, 0.2073) | <0.001 | 0.0056 (0.0032, 0.0079) | <0.001 | 0.0444 (-0.0338, 0.1277) | 0.275 | 0.0002 (-0.0003, 0.0007) | 0.410 |  |  |  |  |  |  |  |  | 0.0700 (0.0129, 0.1370) | 0.031 | 0.0025 (0.0011, 0.0040) | <0.001 |
| AIP | 0.0382 (-0.0224, 0.1084) | 0.266 | 0.0005 (-0.0002, 0.0011) | 0.147 | 0.0221 (-0.0358, 0.1058) | 0.530 | 0.0000 (-0.0001, 0.0002) | 0.679 | -0.0125 (-0.0755, 0.2047) | 0.859 | 0.0000 (-0.0002, 0.0002) | 0.924 | -0.0133 (-0.0515, 0.0947) | 0.729 | 0.0000 (-0.0004, 0.0005) | 0.908 | 0.0064 (-0.0229, 0.0830) | 0.811 | 0.0000 (-0.0002, 0.0002) | 0.770 |
| HbA1c |  |  |  |  | 0.0064 (-0.0614, 0.0960) | 0.874 | 0.0006 (-0.0003, 0.0014) | 0.218 |  |  |  |  | 0.0159 (-0.0326, 0.0753) | 0.559 | 0.0000 (-0.0002, 0.0003) | 0.849 | 0.0991 (0.0386, 0.1646) | 0.002 | 0.0012 (0.0002, 0.0022) | 0.020 |
| TyG-AIP | 0.0482 (-0.0202, 0.1184) | 0.178 | 0.0004 (-0.0002, 0.0010) | 0.178 | 0.0051 (-0.0363, 0.0930) | 0.876 | 0.0001 (-0.0002, 0.0003) | 0.601 | 0.0627 (-0.0988, 0.2492) | 0.480 | 0.0009 (-0.0004, 0.0022) | 0.158 |  |  |  |  |  |  |  |  |
| eGFR | 0.0921 (0.0102, 0.1641) | 0.019 | 0.0015 (0.0003, 0.0026) | 0.012 | -0.0138 (-0.0431, 0.0879) | 0.681 | 0.0001 (-0.0003, 0.0004) | 0.694 |  |  |  |  |  |  |  |  |  |  |  |  |
| UA |  |  |  |  | 0.0242 (-0.0320, 0.1005) | 0.470 | 0.0001 (-0.0002, 0.0004) | 0.488 | 0.0887 (-0.0933, 0.2400) | 0.298 | 0.0005 (-0.0008, 0.0017) | 0.439 |  |  |  |  |  |  |  |  |
| eGFR-CysC | 0.1166 (0.0397, 0.1935) | 0.003 | 0.0057 (0.0036, 0.0078) | <0.001 |  |  |  |  |  |  |  |  |  |  |  |  |  |  |  |  |
| MON | 0.0284 (-0.0389, 0.1035) | 0.432 | 0.0007 (-0.0001, 0.0015) | 0.097 |  |  |  |  |  |  |  |  |  |  |  |  |  |  |  |  |
| IL-6 | 0.0720 (-0.0320, 0.1400) | 0.088 | 0.0002 (-0.0004, 0.0008) | 0.482 |  |  |  |  |  |  |  |  |  |  |  |  |  |  |  |  |
| IL-10 | 0.1460 (0.0753, 0.2151) | <0.001 | 0.0023 (0.0008, 0.0039) | 0.003 |  |  |  |  |  |  |  |  |  |  |  |  |  |  |  |  |
| SIRI | 0.0510 (-0.0123, 0.1278) | 0.174 | 0.0014 (0.0002, 0.0026) | 0.023 |  |  |  |  |  |  |  |  |  |  |  |  |  |  |  |  |
| AISI | 0.0420 (-0.0202, 0.1162) | 0.240 | 0.0009 (-0.0001, 0.0019) | 0.090 |  |  |  |  |  |  |  |  |  |  |  |  |  |  |  |  |
| SII | 0.0223 (-0.0348, 0.1115) | 0.549 | 0.0005 (-0.0002, 0.0013) | 0.185 |  |  |  |  |  |  |  |  |  |  |  |  |  |  |  |  |
| NHR | 0.0425 (-0.0236, 0.1239) | 0.258 | 0.0006 (-0.0002, 0.0013) | 0.137 |  |  |  |  |  |  |  |  |  |  |  |  |  |  |  |  |
| sTNFR | 0.0542 (-0.0420, 0.1535) | 0.258 | 0.0037 (0.0009, 0.0065) | 0.009 |  |  |  |  |  |  |  |  |  |  |  |  |  |  |  |  |
| CRP/ALB |  |  |  |  |  |  |  |  | 0.0216 (-0.0886, 0.1773) | 0.749 | -0.0000 (-0.0000, 0.0000) | 0.756 |  |  |  |  |  |  |  |  |
| HC |  |  |  |  |  |  |  |  |  |  |  |  | 0.0829 (0.0084, 0.1704) | 0.048 | 0.0014 (-0.0001, 0.0028) | 0.074 |  |  |  |  |
| WHR |  |  |  |  |  |  |  |  |  |  |  |  | 0.0259 (-0.0353, 0.1127) | 0.486 | 0.0005 (-0.0004, 0.0014) | 0.266 |  |  |  |  |

Abbreviations: TG: Triglycerides; LDL: Low-density lipoprotein cholesterol; TC/HDL: Ratio of total cholesterol to high-density lipoprotein cholesterol; LDL/HDL: Ratio of low-density lipoprotein cholesterol to high-density lipoprotein cholesterol; TG/HDL: Ratio of triglycerides to high-density lipoprotein cholesterol; AIP: Atherogenic index of plasma; FPG: Fasting plasma glucose; CRP: C-reactive protein; WBC: White blood cell count; eGFR: Estimated glomerular filtration rate; CysC: Cystatin C; TyG-BMI: Triglyceride-glucose–body mass index; TyG-WC: Triglyceride-glucose–waist circumference; TyG-CRP: Triglyceride-glucose–C-reactive protein; TyG-AIP: Triglyceride-glucose–atherogenic index of plasma; TyG-WBC: Triglyceride-glucose–white blood cell count; TyG: Triglyceride-glucose index; RC: Remnant cholesterol; WC: Waist circumference; WHtR: Waist-to-height ratio; TyG-WHtR: Triglyceride-glucose–waist-to-height ratio; TyG-ABSI: Triglyceride-glucose–a body shape index; TyG-WWI: Triglyceride-glucose–weight-adjusted waist index; CTI: C-reactive protein–triglyceride-glucose index; GTI: Glucose-to-triglyceride index; HbA1c: Glycated hemoglobin; UA: Uric acid; eGFR-CysC: Estimated glomerular filtration rate based on serum cystatin C; MON: Monocyte count; IL-6: Interleukin-6; IL-10: Interleukin-10; SIRI: Systemic inflammation response index; AISI: Aggregate index of systemic inflammation; SII: Systemic immune-inflammation index; NHR: Neutrophil-to-high-density lipoprotein cholesterol ratio; sTNFR: Soluble tumor necrosis factor receptor; CRP/ALB: Ratio of C-reactive protein to serum albumin; HC: Hip circumference; WHR: Waist-to-hip ratio.

HR: Hazard ratio; CI: Confidence interval; C-index: Harrell's concordance index; ΔC-index: Change in Harrell's concordance index; NRI: Net reclassification improvement; IDI: Integrated discrimination improvement; I²: Heterogeneity statistic. Pooled estimates were derived from random-effects models.

Adjusted for age, sex, smoking, total cholesterol, antihypertensive medication, high-density lipoprotein cholesterol, and diabetes.

**Supplementary Table 7. Meta-analysis of longitudinal associations and incremental predictive performance of biomarkers in the primary analysis.**

| **Biomarker** | **Cohorts** | **Pooled.HR..95..CI.** | **P.value** | **I.** | **Pooled.ΔC.index..95..CI.** | **P.value.** | **I..** | **Pooled.NRI..95..CI.** | **P.value..** | **I...** | **Pooled.IDI..95..CI.** | **P.value...** | **I....** |
| --- | --- | --- | --- | --- | --- | --- | --- | --- | --- | --- | --- | --- | --- |
| LDL | a, b, c, d, e | 1.0010 (0.9979, 1.0042) | 0.516 | 46.2% | 0.0001 (-0.0007, 0.0010) | 0.750 | 36% | 0.0449 (0.0058, 0.0840) | 0.024 | 0% | 0.0001 (-0.0001, 0.0003) | 0.359 | 26.7% |
| TG | a, b, c, d, e | 0.9998 (0.9993, 1.0003) | 0.455 | 0% | 0.0000 (-0.0001, 0.0001) | 0.706 | 0% | 0.0336 (-0.0019, 0.0690) | 0.064 | 0% | 0.0000 (-0.0001, 0.0001) | 0.788 | 0% |
| TC/HDL | a, b, c, d, e | 1.0819 (0.9888, 1.1838) | 0.087 | 0% | 0.0002 (-0.0003, 0.0007) | 0.517 | 8.9% | 0.0122 (-0.0211, 0.0456) | 0.472 | 0% | 0.0001 (-0.0000, 0.0003) | 0.165 | 0% |
| LDL/HDL | a, b, c, d, e | 1.0490 (0.9143, 1.2035) | 0.495 | 59.4% | 0.0006 (-0.0006, 0.0018) | 0.332 | 33.5% | 0.0631 (0.0208, 0.1054) | 0.003 | 0% | 0.0004 (-0.0001, 0.0009) | 0.110 | 56.5% |
| TG/HDL | a, b, c, d, e | 0.9934 (0.9744, 1.0128) | 0.502 | 0% | -0.0000 (-0.0002, 0.0002) | 0.848 | 0% | 0.0161 (-0.0213, 0.0536) | 0.398 | 0% | 0.0000 (-0.0001, 0.0001) | 0.639 | 0% |
| RC | a, b, c, d, e | 0.9990 (0.9958, 1.0021) | 0.516 | 46.2% | 0.0001 (-0.0007, 0.0010) | 0.750 | 36% | 0.0449 (0.0058, 0.0840) | 0.024 | 0% | 0.0001 (-0.0001, 0.0003) | 0.359 | 26.7% |
| CRP | a, b, c, d, e | 1.0158 (1.0022, 1.0295) | 0.022 | 63.1% | 0.0005 (-0.0005, 0.0014) | 0.331 | 56.4% | 0.0526 (0.0049, 0.1002) | 0.031 | 45% | 0.0008 (-0.0003, 0.0018) | 0.154 | 96.7% |
| WC | a, b, c, d | 1.0126 (1.0062, 1.0190) | <0.001 | 42.8% | 0.0027 (0.0001, 0.0053) | 0.039 | 0% | 0.1144 (0.0708, 0.1580) | <0.001 | 2.9% | 0.0021 (0.0013, 0.0030) | <0.001 | 0% |
| TyG-ABSI | a, b, c, d | 1.0203 (0.9543, 1.0908) | 0.556 | 32.6% | 0.0002 (-0.0002, 0.0005) | 0.363 | 0% | 0.0418 (-0.0018, 0.0855) | 0.060 | 0% | 0.0002 (-0.0002, 0.0005) | 0.323 | 42.3% |
| TyG-WWI | a, b, c, d | 1.0052 (0.9992, 1.0112) | 0.090 | 0% | 0.0003 (-0.0002, 0.0008) | 0.273 | 0% | 0.0266 (-0.0167, 0.0698) | 0.229 | 4.2% | 0.0002 (-0.0002, 0.0007) | 0.312 | 53.4% |
| WHtR | a, b, c, d | 1.0098 (1.0000, 1.0196) | 0.050 | 73.9% | 0.0007 (0.0000, 0.0014) | 0.036 | 0% | 0.0937 (0.0430, 0.1443) | <0.001 | 15.6% | 0.0011 (-0.0001, 0.0022) | 0.065 | 74.3% |
| WBC | a, b, c, d | 1.0169 (0.9855, 1.0493) | 0.295 | 44.4% | 0.0001 (-0.0006, 0.0008) | 0.756 | 0% | 0.0631 (0.0180, 0.1082) | 0.006 | 0% | 0.0003 (-0.0002, 0.0008) | 0.269 | 66.2% |
| GTI | a, b, c, d | 1.0153 (0.9847, 1.0469) | 0.330 | 0% | -0.0001 (-0.0003, 0.0002) | 0.609 | 0% | 0.0180 (-0.0249, 0.0608) | 0.411 | 0% | -0.0000 (-0.0000, 0.0000) | 0.883 | 29.4% |
| FPG | a, b, c, d | 1.0001 (0.9965, 1.0038) | 0.940 | 57.7% | 0.0004 (-0.0001, 0.0010) | 0.140 | 0% | 0.0308 (-0.0169, 0.0786) | 0.205 | 0% | 0.0005 (-0.0008, 0.0018) | 0.445 | 93.7% |
| TyG | a, b, c, d | 0.9983 (0.8793, 1.1333) | 0.979 | 54.5% | 0.0002 (-0.0003, 0.0006) | 0.478 | 0% | 0.0358 (-0.0056, 0.0772) | 0.090 | 0% | 0.0003 (-0.0003, 0.0009) | 0.325 | 79.1% |
| TyG-BMI | a, b, c, d | 1.0022 (1.0010, 1.0034) | <0.001 | 4.3% | 0.0019 (0.0001, 0.0038) | 0.035 | 0% | 0.0744 (0.0300, 0.1188) | 0.001 | 0% | 0.0012 (0.0005, 0.0019) | 0.001 | 14.3% |
| TyG-WC | a, b, c, d | 1.0011 (1.0006, 1.0017) | <0.001 | 0% | 0.0014 (0.0001, 0.0028) | 0.040 | 0% | 0.0897 (0.0443, 0.1350) | <0.001 | 7.1% | 0.0012 (0.0001, 0.0023) | 0.026 | 58.9% |
| TyG-CRP | a, b, c, d | 1.0038 (0.9996, 1.0081) | 0.076 | 81.9% | 0.0004 (-0.0004, 0.0012) | 0.297 | 0% | 0.0304 (-0.0209, 0.0818) | 0.245 | 25.4% | 0.0010 (-0.0006, 0.0026) | 0.210 | 93.7% |
| TyG-WBC | a, b, c, d | 1.0031 (1.0001, 1.0061) | 0.042 | 0% | 0.0002 (-0.0003, 0.0007) | 0.454 | 0% | 0.0626 (0.0150, 0.1103) | 0.010 | 0% | 0.0001 (-0.0001, 0.0003) | 0.467 | 12% |
| TyG-WHtR | a, b, c, d | 1.1032 (0.9826, 1.2385) | 0.096 | 63.7% | 0.0007 (-0.0003, 0.0017) | 0.173 | 22.7% | 0.0662 (0.0228, 0.1095) | 0.003 | 0% | 0.0008 (-0.0002, 0.0018) | 0.139 | 74.2% |
| CTI | a, b, c, d | 1.0562 (0.9805, 1.1376) | 0.149 | 30.5% | 0.0003 (-0.0003, 0.0009) | 0.331 | 0% | 0.0332 (-0.0057, 0.0721) | 0.094 | 0.2% | 0.0002 (-0.0002, 0.0006) | 0.336 | 47.8% |
| CysC | a, d, e | 1.5698 (1.2144, 2.0292) | <0.001 | 61.4% | 0.0039 (-0.0017, 0.0096) | 0.174 | 91% | 0.0835 (0.0336, 0.1334) | 0.001 | 30.8% | 0.0026 (-0.0004, 0.0056) | 0.087 | 93.3% |
| AIP | a, b, c, d, e | 0.9938 (0.9175, 1.0763) | 0.878 | 0% | 0.0001 (-0.0003, 0.0004) | 0.675 | 0% | 0.0121 (-0.0192, 0.0434) | 0.447 | 0% | 0.0000 (-0.0001, 0.0001) | 0.485 | 7.1% |
| HbA1c | a, c, e | 1.0241 (0.9884, 1.0611) | 0.189 | 77.3% | 0.0005 (-0.0003, 0.0013) | 0.240 | 17.8% | 0.0413 (-0.0162, 0.0988) | 0.160 | 57.7% | 0.0005 (-0.0002, 0.0011) | 0.192 | 65.4% |
| TyG-AIP | a, b, d | 0.9924 (0.9808, 1.0042) | 0.206 | 0% | 0.0001 (-0.0007, 0.0010) | 0.791 | 0% | 0.0272 (-0.0183, 0.0728) | 0.241 | 0% | 0.0002 (-0.0001, 0.0005) | 0.235 | 24.7% |
| eGFR | a, d | 0.9976 (0.9898, 1.0055) | 0.551 | 77.4% | 0.0008 (-0.0004, 0.0019) | 0.181 | 0% | 0.0372 (-0.0665, 0.1410) | 0.482 | 76.1% | 0.0007 (-0.0007, 0.0020) | 0.347 | 81.2% |
| UA | a, b | 0.9993 (0.9975, 1.0011) | 0.440 | 0% | 0.0004 (-0.0009, 0.0017) | 0.529 | 0% | 0.0329 (-0.0283, 0.0941) | 0.292 | 0% | 0.0001 (-0.0002, 0.0004) | 0.389 | 0% |
| eGFR-CysC | d | 0.3167 (0.2074, 0.4838) | <0.001 | - | 0.0113 (0.0038, 0.0189) | 0.003 | - | 0.1166 (0.0397, 0.1935) | 0.003 | - | 0.0057 (0.0036, 0.0078) | <0.001 | - |
| MON | d | 1.4607 (0.9885, 2.1584) | 0.057 | - | 0.0014 (-0.0013, 0.0042) | 0.309 | - | 0.0284 (-0.0389, 0.1035) | 0.432 | - | 0.0007 (-0.0001, 0.0015) | 0.097 | - |
| IL-6 | d | 1.0088 (0.9953, 1.0226) | 0.203 | - | 0.0009 (-0.0008, 0.0026) | 0.287 | - | 0.0720 (-0.0320, 0.1400) | 0.088 | - | 0.0002 (-0.0004, 0.0008) | 0.482 | - |
| IL-10 | d | 1.0899 (1.0409, 1.1411) | <0.001 | - | 0.0040 (-0.0009, 0.0089) | 0.111 | - | 0.1460 (0.0753, 0.2151) | <0.001 | - | 0.0023 (0.0008, 0.0039) | 0.003 | - |
| SIRI | d | 1.1031 (1.0268, 1.1850) | 0.007 | - | 0.0026 (-0.0005, 0.0057) | 0.106 | - | 0.0510 (-0.0123, 0.1278) | 0.174 | - | 0.0014 (0.0002, 0.0026) | 0.023 | - |
| AISI | d | 1.0002 (1.0000, 1.0005) | 0.038 | - | 0.0017 (-0.0007, 0.0041) | 0.157 | - | 0.0420 (-0.0202, 0.1162) | 0.240 | - | 0.0009 (-0.0001, 0.0019) | 0.090 | - |
| SII | d | 1.0002 (1.0000, 1.0004) | 0.099 | - | 0.0012 (-0.0009, 0.0033) | 0.275 | - | 0.0223 (-0.0348, 0.1115) | 0.549 | - | 0.0005 (-0.0002, 0.0013) | 0.185 | - |
| NHR | d | 1.2456 (0.9759, 1.5899) | 0.078 | - | 0.0014 (-0.0012, 0.0040) | 0.293 | - | 0.0425 (-0.0236, 0.1239) | 0.258 | - | 0.0006 (-0.0002, 0.0013) | 0.137 | - |
| sTNFR | d | 1.0001 (1.0000, 1.0001) | <0.001 | - | 0.0055 (0.0024, 0.0087) | <0.001 | - | 0.0542 (-0.0420, 0.1535) | 0.258 | - | 0.0037 (0.0009, 0.0065) | 0.009 | - |
| CRP/ALB | b | 1.0493 (0.4026, 2.7345) | 0.922 | - | -0.0001 (-0.0010, 0.0008) | 0.811 | - | 0.0216 (-0.0886, 0.1773) | 0.749 | - | -0.0000 (-0.0000, 0.0000) | 0.756 | - |
| HC | c | 1.0077 (1.0003, 1.0153) | 0.042 | - | 0.0018 (-0.0012, 0.0048) | 0.234 | - | 0.0829 (0.0084, 0.1704) | 0.048 | - | 0.0014 (-0.0001, 0.0028) | 0.074 | - |
| WHR | c | 1.0078 (0.9962, 1.0196) | 0.189 | - | 0.0007 (-0.0013, 0.0027) | 0.499 | - | 0.0259 (-0.0353, 0.1127) | 0.486 | - | 0.0005 (-0.0004, 0.0014) | 0.266 | - |

Abbreviations: TG: Triglycerides; LDL: Low-density lipoprotein cholesterol; TC/HDL: Ratio of total cholesterol to high-density lipoprotein cholesterol; LDL/HDL: Ratio of low-density lipoprotein cholesterol to high-density lipoprotein cholesterol; TG/HDL: Ratio of triglycerides to high-density lipoprotein cholesterol; AIP: Atherogenic index of plasma; FPG: Fasting plasma glucose; CRP: C-reactive protein; WBC: White blood cell count; eGFR: Estimated glomerular filtration rate; CysC: Cystatin C; TyG-BMI: Triglyceride-glucose–body mass index; TyG-WC: Triglyceride-glucose–waist circumference; TyG-CRP: Triglyceride-glucose–C-reactive protein; TyG-AIP: Triglyceride-glucose–atherogenic index of plasma; TyG-WBC: Triglyceride-glucose–white blood cell count; TyG: Triglyceride-glucose index; RC: Remnant cholesterol; WC: Waist circumference; WHtR: Waist-to-height ratio; TyG-WHtR: Triglyceride-glucose–waist-to-height ratio; TyG-ABSI: Triglyceride-glucose–a body shape index; TyG-WWI: Triglyceride-glucose–weight-adjusted waist index; CTI: C-reactive protein–triglyceride-glucose index; GTI: Glucose-to-triglyceride index; HbA1c: Glycated hemoglobin; UA: Uric acid; eGFR-CysC: Estimated glomerular filtration rate based on serum cystatin C; MON: Monocyte count; IL-6: Interleukin-6; IL-10: Interleukin-10; SIRI: Systemic inflammation response index; AISI: Aggregate index of systemic inflammation; SII: Systemic immune-inflammation index; NHR: Neutrophil-to-high-density lipoprotein cholesterol ratio; sTNFR: Soluble tumor necrosis factor receptor; CRP/ALB: Ratio of C-reactive protein to serum albumin; HC: Hip circumference; WHR: Waist-to-hip ratio.

HR: Hazard ratio; CI: Confidence interval; C-index: Harrell's concordance index; ΔC-index: Change in Harrell's concordance index; NRI: Net reclassification improvement; IDI: Integrated discrimination improvement; I²: Heterogeneity statistic. Pooled estimates were derived from random-effects models.

Adjusted for age, sex, smoking, total cholesterol, antihypertensive medication, high-density lipoprotein cholesterol, and diabetes.

Cohorts: a = CHARLS, b = CLHLS, c = ELSA, d = HRS, e = SHARE.

**Supplementary Table 8. Meta-analysis of longitudinal associations and incremental predictive performance of biomarkers in sensitivity analysis 1 (excluding first-wave incident cardiovascular disease).**

| **Biomarker** | **Cohorts** | **Pooled.HR..95..CI.** | **P.value** | **I.** | **Pooled.ΔC.index..95..CI.** | **P.value.** | **I..** | **Pooled.NRI..95..CI.** | **P.value..** | **I...** | **Pooled.IDI..95..CI.** | **P.value...** | **I....** |
| --- | --- | --- | --- | --- | --- | --- | --- | --- | --- | --- | --- | --- | --- |
| LDL | a, b, c, d, e | 1.0009 (0.9973, 1.0045) | 0.632 | 46.2% | 0.0001 (-0.0003, 0.0005) | 0.682 | 0.1% | 0.0431 (0.0001, 0.0861) | 0.049 | 0% | 0.0000 (-0.0001, 0.0002) | 0.575 | 39.4% |
| TG | a, b, c, d, e | 0.9999 (0.9993, 1.0004) | 0.612 | 0% | 0.0001 (-0.0002, 0.0004) | 0.426 | 0% | 0.0306 (-0.0104, 0.0716) | 0.144 | 0% | 0.0000 (-0.0001, 0.0001) | 0.956 | 0% |
| TC/HDL | a, b, c, d, e | 1.0879 (0.9824, 1.2048) | 0.106 | 0% | 0.0000 (-0.0005, 0.0005) | 0.850 | 0% | 0.0192 (-0.0185, 0.0569) | 0.318 | 0% | 0.0001 (-0.0001, 0.0003) | 0.324 | 19.5% |
| LDL/HDL | a, b, c, d, e | 1.0277 (0.9034, 1.1690) | 0.678 | 39.4% | 0.0004 (-0.0006, 0.0015) | 0.416 | 21.3% | 0.0559 (0.0107, 0.1011) | 0.015 | 0% | 0.0001 (-0.0001, 0.0003) | 0.394 | 8% |
| TG/HDL | a, b, c, d, e | 0.9967 (0.9757, 1.0182) | 0.761 | 0% | 0.0000 (-0.0003, 0.0004) | 0.785 | 0% | 0.0248 (-0.0207, 0.0704) | 0.285 | 0% | 0.0000 (-0.0001, 0.0001) | 0.480 | 12.8% |
| RC | a, b, c, d, e | 0.9991 (0.9955, 1.0027) | 0.632 | 46.2% | 0.0001 (-0.0003, 0.0005) | 0.682 | 0.1% | 0.0431 (0.0001, 0.0861) | 0.049 | 0% | 0.0000 (-0.0001, 0.0002) | 0.575 | 39.4% |
| CRP | a, b, c, d, e | 1.0178 (1.0017, 1.0342) | 0.030 | 59% | 0.0013 (0.0000, 0.0026) | 0.050 | 0% | 0.0639 (0.0234, 0.1045) | 0.002 | 3.4% | 0.0008 (-0.0002, 0.0017) | 0.109 | 79.2% |
| WC | a, b, c, d | 1.0153 (1.0065, 1.0243) | <0.001 | 57.1% | 0.0040 (0.0003, 0.0077) | 0.036 | 0% | 0.1238 (0.0742, 0.1734) | <0.001 | 0% | 0.0022 (0.0010, 0.0034) | <0.001 | 37.2% |
| TyG-ABSI | a, b, c, d | 1.0138 (0.9717, 1.0579) | 0.526 | 9.4% | 0.0001 (-0.0003, 0.0005) | 0.608 | 0% | 0.0336 (-0.0243, 0.0915) | 0.256 | 15% | 0.0001 (-0.0002, 0.0004) | 0.598 | 60.2% |
| TyG-WWI | a, b, c, d | 1.0064 (0.9997, 1.0130) | 0.060 | 0% | 0.0001 (-0.0001, 0.0003) | 0.592 | 0% | 0.0461 (-0.0018, 0.0940) | 0.059 | 0.1% | 0.0002 (-0.0003, 0.0006) | 0.458 | 58.8% |
| WHtR | a, b, c, d | 1.0107 (1.0002, 1.0214) | 0.046 | 71.7% | 0.0013 (0.0003, 0.0022) | 0.009 | 0% | 0.0882 (0.0363, 0.1401) | <0.001 | 0% | 0.0011 (-0.0001, 0.0022) | 0.070 | 69.8% |
| WBC | a, b, c, d | 1.0255 (0.9904, 1.0618) | 0.157 | 37.9% | 0.0003 (-0.0004, 0.0010) | 0.406 | 0% | 0.0797 (0.0275, 0.1319) | 0.003 | 3.4% | 0.0005 (-0.0003, 0.0012) | 0.210 | 71.1% |
| GTI | a, b, c, d | 1.0069 (0.9678, 1.0475) | 0.734 | 0% | 0.0001 (-0.0001, 0.0003) | 0.505 | 0% | 0.0447 (-0.0044, 0.0939) | 0.074 | 0% | 0.0000 (-0.0001, 0.0001) | 0.974 | 0% |
| FPG | a, b, c, d | 1.0004 (0.9963, 1.0045) | 0.855 | 52.5% | 0.0004 (-0.0006, 0.0014) | 0.411 | 0% | 0.0275 (-0.0247, 0.0797) | 0.302 | 0% | 0.0003 (-0.0001, 0.0008) | 0.107 | 18.4% |
| TyG | a, b, c, d | 1.0035 (0.8749, 1.1509) | 0.961 | 44.6% | 0.0000 (-0.0000, 0.0000) | 0.729 | 0% | 0.0257 (-0.0268, 0.0781) | 0.338 | 9.1% | 0.0002 (-0.0004, 0.0008) | 0.426 | 76.4% |
| TyG-BMI | a, b, c, d | 1.0026 (1.0013, 1.0040) | <0.001 | 0% | 0.0026 (-0.0000, 0.0051) | 0.052 | 0% | 0.0727 (0.0178, 0.1277) | 0.009 | 17.7% | 0.0012 (0.0005, 0.0019) | <0.001 | 0% |
| TyG-WC | a, b, c, d | 1.0014 (1.0006, 1.0021) | <0.001 | 14.8% | 0.0022 (0.0000, 0.0044) | 0.048 | 0% | 0.0864 (0.0377, 0.1352) | <0.001 | 0% | 0.0013 (0.0003, 0.0023) | 0.008 | 39.7% |
| TyG-CRP | a, b, c, d | 1.0034 (0.9991, 1.0077) | 0.120 | 75.3% | 0.0013 (-0.0001, 0.0027) | 0.070 | 0% | 0.0372 (-0.0113, 0.0858) | 0.133 | 0% | 0.0006 (-0.0007, 0.0019) | 0.359 | 91.5% |
| TyG-WBC | a, b, c, d | 1.0045 (1.0010, 1.0079) | 0.011 | 0% | 0.0005 (-0.0004, 0.0013) | 0.253 | 0% | 0.0629 (0.0113, 0.1145) | 0.017 | 0% | 0.0001 (-0.0001, 0.0004) | 0.334 | 0% |
| TyG-WHtR | a, b, c, d | 1.1065 (0.9823, 1.2464) | 0.096 | 59.6% | 0.0009 (0.0000, 0.0017) | 0.038 | 0% | 0.0614 (0.0137, 0.1091) | 0.012 | 0% | 0.0007 (-0.0002, 0.0017) | 0.145 | 66.9% |
| CTI | a, b, c, d | 1.0726 (1.0000, 1.1504) | 0.050 | 0% | 0.0003 (-0.0007, 0.0013) | 0.549 | 17.8% | 0.0267 (-0.0178, 0.0712) | 0.240 | 0% | 0.0000 (-0.0001, 0.0001) | 0.525 | 1.7% |
| CysC | a, d, e | 1.5669 (1.2196, 2.0130) | <0.001 | 40.1% | 0.0036 (-0.0013, 0.0085) | 0.151 | 76.6% | 0.0687 (0.0206, 0.1168) | 0.005 | 0% | 0.0016 (-0.0001, 0.0033) | 0.059 | 81.7% |
| AIP | a, b, c, d, e | 1.0056 (0.9156, 1.1046) | 0.906 | 0% | 0.0003 (-0.0004, 0.0010) | 0.382 | 0% | 0.0197 (-0.0168, 0.0563) | 0.290 | 0% | 0.0001 (-0.0001, 0.0003) | 0.243 | 0% |
| HbA1c | a, c, e | 1.0290 (0.9861, 1.0738) | 0.188 | 76.7% | 0.0003 (-0.0006, 0.0012) | 0.568 | 15.5% | 0.0528 (-0.0198, 0.1254) | 0.154 | 66% | 0.0005 (-0.0003, 0.0014) | 0.211 | 73% |
| TyG-AIP | a, b, d | 0.9925 (0.9793, 1.0059) | 0.273 | 0% | 0.0004 (-0.0008, 0.0016) | 0.499 | 0% | 0.0320 (-0.0214, 0.0853) | 0.240 | 0% | 0.0007 (-0.0006, 0.0020) | 0.277 | 92.6% |
| eGFR | a, d | 0.9976 (0.9867, 1.0085) | 0.660 | 84.3% | 0.0018 (-0.0004, 0.0040) | 0.101 | 0% | 0.0394 (-0.0312, 0.1099) | 0.274 | 36.8% | 0.0007 (-0.0006, 0.0021) | 0.290 | 75.6% |
| UA | a, b | 1.0003 (0.9976, 1.0030) | 0.839 | 0% | 0.0007 (-0.0010, 0.0024) | 0.420 | 0% | 0.0391 (-0.0309, 0.1092) | 0.273 | 0% | 0.0001 (-0.0003, 0.0005) | 0.488 | 0% |
| eGFR-CysC | d | 0.4497 (0.2606, 0.7760) | 0.004 | - | 0.0056 (-0.0014, 0.0125) | 0.116 | - | 0.0329 (-0.0539, 0.1290) | 0.481 | - | 0.0020 (0.0008, 0.0033) | 0.002 | - |
| MON | d | 1.5121 (0.9081, 2.5179) | 0.112 | - | 0.0015 (-0.0024, 0.0053) | 0.456 | - | 0.0332 (-0.0559, 0.1366) | 0.493 | - | 0.0005 (-0.0002, 0.0013) | 0.143 | - |
| IL-6 | d | 1.0147 (0.9975, 1.0322) | 0.094 | - | 0.0035 (-0.0005, 0.0074) | 0.085 | - | 0.0847 (-0.0195, 0.1777) | 0.094 | - | 0.0003 (-0.0005, 0.0011) | 0.438 | - |
| IL-10 | d | 1.0561 (0.9922, 1.1242) | 0.086 | - | 0.0011 (-0.0029, 0.0051) | 0.593 | - | 0.1008 (-0.0264, 0.1914) | 0.051 | - | 0.0007 (-0.0001, 0.0015) | 0.108 | - |
| SIRI | d | 1.1010 (1.0029, 1.2086) | 0.043 | - | 0.0024 (-0.0014, 0.0062) | 0.221 | - | 0.0303 (-0.0389, 0.1318) | 0.503 | - | 0.0009 (-0.0001, 0.0019) | 0.086 | - |
| AISI | d | 1.0003 (1.0000, 1.0006) | 0.046 | - | 0.0022 (-0.0014, 0.0058) | 0.226 | - | 0.0306 (-0.0419, 0.1357) | 0.501 | - | 0.0009 (-0.0003, 0.0021) | 0.126 | - |
| SII | d | 1.0002 (1.0000, 1.0004) | 0.114 | - | 0.0017 (-0.0015, 0.0049) | 0.300 | - | 0.0240 (-0.0427, 0.1277) | 0.589 | - | 0.0005 (-0.0004, 0.0014) | 0.255 | - |
| NHR | d | 1.2686 (0.9257, 1.7386) | 0.139 | - | 0.0024 (-0.0011, 0.0060) | 0.182 | - | 0.0650 (-0.0288, 0.1685) | 0.194 | - | 0.0004 (-0.0003, 0.0010) | 0.278 | - |
| sTNFR | d | 1.0001 (1.0000, 1.0001) | 0.001 | - | 0.0053 (0.0010, 0.0097) | 0.017 | - | 0.0135 (-0.0945, 0.1534) | 0.831 | - | 0.0023 (-0.0003, 0.0048) | 0.078 | - |
| CRP/ALB | b | 0.5215 (0.0565, 4.8131) | 0.566 | - | 0.0012 (-0.0046, 0.0070) | 0.689 | - | 0.0886 (-0.1039, 0.3357) | 0.433 | - | 0.0000 (-0.0019, 0.0020) | 0.980 | - |
| HC | c | 1.0097 (1.0016, 1.0179) | 0.020 | - | 0.0024 (-0.0021, 0.0069) | 0.295 | - | 0.0814 (0.0008, 0.1799) | 0.080 | - | 0.0017 (0.0000, 0.0034) | 0.045 | - |
| WHR | c | 1.0106 (0.9979, 1.0236) | 0.103 | - | 0.0008 (-0.0025, 0.0040) | 0.636 | - | 0.0343 (-0.0317, 0.1290) | 0.400 | - | 0.0008 (-0.0004, 0.0019) | 0.190 | - |

Abbreviations: TG: Triglycerides; LDL: Low-density lipoprotein cholesterol; TC/HDL: Ratio of total cholesterol to high-density lipoprotein cholesterol; LDL/HDL: Ratio of low-density lipoprotein cholesterol to high-density lipoprotein cholesterol; TG/HDL: Ratio of triglycerides to high-density lipoprotein cholesterol; AIP: Atherogenic index of plasma; FPG: Fasting plasma glucose; CRP: C-reactive protein; WBC: White blood cell count; eGFR: Estimated glomerular filtration rate; CysC: Cystatin C; TyG-BMI: Triglyceride-glucose–body mass index; TyG-WC: Triglyceride-glucose–waist circumference; TyG-CRP: Triglyceride-glucose–C-reactive protein; TyG-AIP: Triglyceride-glucose–atherogenic index of plasma; TyG-WBC: Triglyceride-glucose–white blood cell count; TyG: Triglyceride-glucose index; RC: Remnant cholesterol; WC: Waist circumference; WHtR: Waist-to-height ratio; TyG-WHtR: Triglyceride-glucose–waist-to-height ratio; TyG-ABSI: Triglyceride-glucose–a body shape index; TyG-WWI: Triglyceride-glucose–weight-adjusted waist index; CTI: C-reactive protein–triglyceride-glucose index; GTI: Glucose-to-triglyceride index; HbA1c: Glycated hemoglobin; UA: Uric acid; eGFR-CysC: Estimated glomerular filtration rate based on serum cystatin C; MON: Monocyte count; IL-6: Interleukin-6; IL-10: Interleukin-10; SIRI: Systemic inflammation response index; AISI: Aggregate index of systemic inflammation; SII: Systemic immune-inflammation index; NHR: Neutrophil-to-high-density lipoprotein cholesterol ratio; sTNFR: Soluble tumor necrosis factor receptor; CRP/ALB: Ratio of C-reactive protein to serum albumin; HC: Hip circumference; WHR: Waist-to-hip ratio.

HR: Hazard ratio; CI: Confidence interval; C-index: Harrell's concordance index; ΔC-index: Change in Harrell's concordance index; NRI: Net reclassification improvement; IDI: Integrated discrimination improvement; I²: Heterogeneity statistic. Pooled estimates were derived from random-effects models.

Adjusted for age, sex, smoking, total cholesterol, antihypertensive medication, high-density lipoprotein cholesterol, and diabetes.

Cohorts: a = CHARLS, b = CLHLS, c = ELSA, d = HRS, e = SHARE.

**Supplementary Table 9. Meta-analysis of longitudinal associations and incremental predictive performance of biomarkers in sensitivity analysis 2 (excluding baseline hypertension or diabetes).**

| **Biomarker** | **Cohorts** | **Pooled.HR..95..CI.** | **P.value** | **I.** | **Pooled.ΔC.index..95..CI.** | **P.value.** | **I..** | **Pooled.NRI..95..CI.** | **P.value..** | **I...** | **Pooled.IDI..95..CI.** | **P.value...** | **I....** |
| --- | --- | --- | --- | --- | --- | --- | --- | --- | --- | --- | --- | --- | --- |
| LDL | a, b, c, d, e | 1.0019 (0.9958, 1.0080) | 0.540 | 61.9% | 0.0006 (-0.0008, 0.0021) | 0.382 | 0% | 0.0770 (0.0272, 0.1267) | 0.002 | 0% | 0.0004 (-0.0001, 0.0009) | 0.134 | 49.2% |
| TG | a, b, c, d, e | 0.9998 (0.9988, 1.0008) | 0.724 | 23.7% | 0.0004 (-0.0004, 0.0012) | 0.327 | 0% | 0.0445 (-0.0027, 0.0917) | 0.065 | 0% | 0.0001 (-0.0001, 0.0004) | 0.367 | 28.4% |
| TC/HDL | a, b, c, d, e | 1.1351 (0.9385, 1.3728) | 0.192 | 40.8% | 0.0002 (-0.0004, 0.0008) | 0.518 | 0% | 0.0390 (-0.0057, 0.0838) | 0.087 | 0% | 0.0002 (-0.0001, 0.0005) | 0.155 | 9.4% |
| LDL/HDL | a, b, c, d, e | 1.0744 (0.8409, 1.3727) | 0.566 | 73.6% | 0.0010 (-0.0005, 0.0024) | 0.182 | 0% | 0.0881 (0.0329, 0.1434) | 0.002 | 0% | 0.0008 (-0.0000, 0.0016) | 0.058 | 59.3% |
| TG/HDL | a, b, c, d, e | 1.0024 (0.9625, 1.0439) | 0.908 | 18.1% | 0.0005 (-0.0003, 0.0013) | 0.210 | 0% | 0.0395 (-0.0088, 0.0879) | 0.109 | 0% | 0.0001 (-0.0001, 0.0004) | 0.341 | 11.5% |
| RC | a, b, c, d, e | 0.9981 (0.9921, 1.0042) | 0.540 | 61.9% | 0.0006 (-0.0008, 0.0021) | 0.382 | 0% | 0.0770 (0.0272, 0.1267) | 0.002 | 0% | 0.0004 (-0.0001, 0.0009) | 0.134 | 49.2% |
| CRP | a, b, c, d, e | 1.0093 (0.9953, 1.0235) | 0.196 | 35.7% | -0.0001 (-0.0005, 0.0003) | 0.718 | 0% | 0.0622 (0.0112, 0.1131) | 0.017 | 0% | 0.0004 (-0.0003, 0.0012) | 0.281 | 86.8% |
| WC | a, b, c, d | 1.0121 (1.0037, 1.0204) | 0.004 | 40.8% | 0.0019 (-0.0018, 0.0055) | 0.316 | 42.2% | 0.1230 (0.0569, 0.1890) | <0.001 | 19.4% | 0.0018 (-0.0001, 0.0037) | 0.063 | 79.7% |
| TyG-ABSI | a, b, c, d | 1.0151 (0.9761, 1.0557) | 0.452 | 5.2% | 0.0008 (-0.0003, 0.0019) | 0.169 | 0% | 0.0572 (-0.0057, 0.1201) | 0.075 | 0% | 0.0002 (-0.0002, 0.0006) | 0.279 | 12.7% |
| TyG-WWI | a, b, c, d | 1.0069 (0.9994, 1.0145) | 0.073 | 0% | 0.0012 (-0.0004, 0.0027) | 0.154 | 0% | 0.0455 (-0.0126, 0.1035) | 0.125 | 0% | 0.0004 (-0.0002, 0.0011) | 0.210 | 42.6% |
| WHtR | a, b, c, d | 1.0173 (1.0093, 1.0253) | <0.001 | 0% | 0.0024 (-0.0011, 0.0059) | 0.174 | 0% | 0.0944 (0.0283, 0.1605) | 0.005 | 12.9% | 0.0017 (0.0000, 0.0033) | 0.048 | 71.1% |
| WBC | a, b, c, d | 1.0178 (0.9823, 1.0546) | 0.330 | 21.3% | 0.0001 (-0.0004, 0.0006) | 0.729 | 0% | 0.0582 (-0.0015, 0.1178) | 0.056 | 0% | 0.0000 (-0.0001, 0.0001) | 0.694 | 0% |
| GTI | a, b, c, d | 0.9967 (0.9582, 1.0368) | 0.869 | 0% | 0.0001 (-0.0007, 0.0009) | 0.840 | 0% | 0.0153 (-0.0416, 0.0721) | 0.599 | 0% | 0.0000 (-0.0001, 0.0001) | 0.817 | 0% |
| FPG | a, b, c, d | 1.0013 (0.9947, 1.0080) | 0.695 | 46.6% | 0.0001 (-0.0002, 0.0004) | 0.424 | 0% | 0.0173 (-0.0449, 0.0796) | 0.585 | 0% | 0.0007 (-0.0016, 0.0029) | 0.556 | 98.9% |
| TyG | a, b, c, d | 1.0235 (0.8946, 1.1708) | 0.735 | 25.3% | 0.0002 (-0.0010, 0.0015) | 0.714 | 0% | 0.0332 (-0.0199, 0.0863) | 0.221 | 0% | 0.0003 (-0.0002, 0.0008) | 0.246 | 35.9% |
| TyG-BMI | a, b, c, d | 1.0027 (1.0006, 1.0049) | 0.012 | 20% | 0.0024 (-0.0006, 0.0053) | 0.115 | 0% | 0.0777 (0.0197, 0.1356) | 0.009 | 0% | 0.0010 (0.0001, 0.0018) | 0.022 | 9.7% |
| TyG-WC | a, b, c, d | 1.0012 (1.0005, 1.0019) | <0.001 | 0% | 0.0026 (-0.0003, 0.0055) | 0.085 | 0% | 0.1108 (0.0518, 0.1699) | <0.001 | 0% | 0.0013 (0.0004, 0.0022) | 0.004 | 0% |
| TyG-CRP | a, b, c, d | 1.0047 (0.9974, 1.0120) | 0.206 | 81.3% | 0.0009 (-0.0009, 0.0026) | 0.326 | 0% | 0.0598 (0.0017, 0.1179) | 0.044 | 0.2% | 0.0011 (-0.0003, 0.0024) | 0.112 | 70.2% |
| TyG-WBC | a, b, c, d | 1.0036 (0.9993, 1.0080) | 0.102 | 0% | 0.0003 (-0.0008, 0.0014) | 0.564 | 9.7% | 0.0521 (-0.0066, 0.1108) | 0.082 | 0% | 0.0002 (-0.0002, 0.0006) | 0.353 | 20.9% |
| TyG-WHtR | a, b, c, d | 1.1780 (1.0678, 1.2996) | 0.001 | 0% | 0.0027 (-0.0002, 0.0056) | 0.066 | 0% | 0.0931 (0.0326, 0.1536) | 0.003 | 0% | 0.0012 (0.0003, 0.0020) | 0.006 | 0% |
| CTI | a, b, c, d | 1.0946 (0.9867, 1.2143) | 0.088 | 34.2% | 0.0007 (-0.0010, 0.0024) | 0.431 | 0% | 0.0638 (0.0076, 0.1201) | 0.026 | 0.1% | 0.0007 (-0.0004, 0.0018) | 0.205 | 79.1% |
| CysC | a, d, e | 1.6783 (1.0728, 2.6256) | 0.023 | 61% | 0.0009 (-0.0015, 0.0033) | 0.468 | 26.5% | 0.0488 (-0.0128, 0.1104) | 0.121 | 0% | 0.0021 (-0.0010, 0.0052) | 0.181 | 90.8% |
| AIP | a, b, c, d, e | 1.0377 (0.9296, 1.1584) | 0.509 | 0% | 0.0005 (-0.0007, 0.0016) | 0.429 | 0% | 0.0217 (-0.0240, 0.0674) | 0.352 | 0% | 0.0002 (-0.0001, 0.0005) | 0.172 | 0% |
| HbA1c | a, c, e | 1.0375 (0.9803, 1.0981) | 0.203 | 78% | -0.0000 (-0.0002, 0.0002) | 0.881 | 0% | 0.0532 (-0.0220, 0.1284) | 0.165 | 59.8% | 0.0007 (-0.0004, 0.0017) | 0.220 | 69.5% |
| TyG-AIP | a, b, d | 0.9910 (0.9747, 1.0075) | 0.284 | 0% | 0.0001 (-0.0016, 0.0017) | 0.945 | 0% | 0.0216 (-0.0409, 0.0841) | 0.497 | 0% | 0.0002 (-0.0001, 0.0005) | 0.191 | 0% |
| eGFR | a, d | 0.9968 (0.9842, 1.0096) | 0.622 | 77.7% | 0.0006 (-0.0018, 0.0029) | 0.629 | 0% | 0.0578 (-0.0604, 0.1759) | 0.338 | 61.4% | 0.0009 (-0.0009, 0.0027) | 0.335 | 63.3% |
| UA | a, b | 0.9992 (0.9970, 1.0014) | 0.470 | 0% | 0.0002 (-0.0006, 0.0009) | 0.660 | 0% | 0.0246 (-0.0456, 0.0949) | 0.492 | 0% | 0.0000 (-0.0001, 0.0001) | 0.694 | 0% |
| eGFR-CysC | d | 0.4187 (0.1930, 0.9083) | 0.028 | - | 0.0079 (-0.0025, 0.0183) | 0.136 | - | -0.0193 (-0.1230, 0.1330) | 0.776 | - | 0.0029 (0.0005, 0.0052) | 0.016 | - |
| MON | d | 1.4695 (0.7030, 3.0717) | 0.306 | - | 0.0013 (-0.0034, 0.0060) | 0.577 | - | -0.0052 (-0.0847, 0.1609) | 0.933 | - | 0.0005 (-0.0007, 0.0017) | 0.401 | - |
| IL-6 | d | 1.0065 (0.9806, 1.0331) | 0.628 | - | 0.0017 (-0.0006, 0.0041) | 0.150 | - | 0.0116 (-0.0684, 0.1722) | 0.850 | - | -0.0000 (-0.0006, 0.0005) | 0.893 | - |
| IL-10 | d | 1.1094 (1.0232, 1.2030) | 0.012 | - | 0.0040 (-0.0052, 0.0132) | 0.398 | - | 0.1782 (0.0141, 0.2960) | 0.011 | - | 0.0028 (0.0000, 0.0055) | 0.048 | - |
| SIRI | d | 1.0471 (0.9000, 1.2182) | 0.551 | - | 0.0015 (-0.0011, 0.0040) | 0.268 | - | -0.0277 (-0.1022, 0.1587) | 0.692 | - | 0.0000 (-0.0007, 0.0007) | 0.908 | - |
| AISI | d | 1.0001 (0.9995, 1.0006) | 0.825 | - | 0.0004 (-0.0006, 0.0015) | 0.412 | - | -0.0742 (-0.1395, 0.1877) | 0.432 | - | -0.0000 (-0.0004, 0.0003) | 0.877 | - |
| SII | d | 1.0000 (0.9996, 1.0004) | 0.892 | - | 0.0003 (-0.0004, 0.0010) | 0.404 | - | 0.0099 (-0.0710, 0.1455) | 0.861 | - | -0.0000 (-0.0003, 0.0002) | 0.838 | - |
| NHR | d | 1.1913 (0.7397, 1.9187) | 0.472 | - | 0.0010 (-0.0022, 0.0042) | 0.539 | - | 0.0245 (-0.0573, 0.1616) | 0.667 | - | 0.0002 (-0.0006, 0.0010) | 0.622 | - |
| sTNFR | d | 1.0002 (1.0001, 1.0003) | 0.004 | - | 0.0053 (-0.0010, 0.0115) | 0.099 | - | 0.0233 (-0.0986, 0.1721) | 0.729 | - | 0.0043 (-0.0017, 0.0103) | 0.162 | - |
| CRP/ALB | b | 1.2831 (0.4589, 3.5873) | 0.635 | - | -0.0008 (-0.0068, 0.0052) | 0.795 | - | 0.0775 (-0.1114, 0.2432) | 0.401 | - | 0.0001 (-0.0006, 0.0009) | 0.689 | - |
| HC | c | 1.0106 (1.0010, 1.0203) | 0.030 | - | 0.0026 (-0.0027, 0.0078) | 0.340 | - | 0.1084 (-0.0061, 0.2100) | 0.044 | - | 0.0017 (-0.0002, 0.0036) | 0.082 | - |
| WHR | c | 1.0098 (0.9951, 1.0247) | 0.194 | - | 0.0013 (-0.0019, 0.0046) | 0.423 | - | 0.0487 (-0.0310, 0.1641) | 0.325 | - | 0.0006 (-0.0006, 0.0019) | 0.292 | - |

Abbreviations: TG: Triglycerides; LDL: Low-density lipoprotein cholesterol; TC/HDL: Ratio of total cholesterol to high-density lipoprotein cholesterol; LDL/HDL: Ratio of low-density lipoprotein cholesterol to high-density lipoprotein cholesterol; TG/HDL: Ratio of triglycerides to high-density lipoprotein cholesterol; AIP: Atherogenic index of plasma; FPG: Fasting plasma glucose; CRP: C-reactive protein; WBC: White blood cell count; eGFR: Estimated glomerular filtration rate; CysC: Cystatin C; TyG-BMI: Triglyceride-glucose–body mass index; TyG-WC: Triglyceride-glucose–waist circumference; TyG-CRP: Triglyceride-glucose–C-reactive protein; TyG-AIP: Triglyceride-glucose–atherogenic index of plasma; TyG-WBC: Triglyceride-glucose–white blood cell count; TyG: Triglyceride-glucose index; RC: Remnant cholesterol; WC: Waist circumference; WHtR: Waist-to-height ratio; TyG-WHtR: Triglyceride-glucose–waist-to-height ratio; TyG-ABSI: Triglyceride-glucose–a body shape index; TyG-WWI: Triglyceride-glucose–weight-adjusted waist index; CTI: C-reactive protein–triglyceride-glucose index; GTI: Glucose-to-triglyceride index; HbA1c: Glycated hemoglobin; UA: Uric acid; eGFR-CysC: Estimated glomerular filtration rate based on serum cystatin C; MON: Monocyte count; IL-6: Interleukin-6; IL-10: Interleukin-10; SIRI: Systemic inflammation response index; AISI: Aggregate index of systemic inflammation; SII: Systemic immune-inflammation index; NHR: Neutrophil-to-high-density lipoprotein cholesterol ratio; sTNFR: Soluble tumor necrosis factor receptor; CRP/ALB: Ratio of C-reactive protein to serum albumin; HC: Hip circumference; WHR: Waist-to-hip ratio.

HR: Hazard ratio; CI: Confidence interval; C-index: Harrell's concordance index; ΔC-index: Change in Harrell's concordance index; NRI: Net reclassification improvement; IDI: Integrated discrimination improvement; I²: Heterogeneity statistic. Pooled estimates were derived from random-effects models.

Adjusted for age, sex, smoking, total cholesterol, antihypertensive medication, high-density lipoprotein cholesterol, and diabetes.

Cohorts: a = CHARLS, b = CLHLS, c = ELSA, d = HRS, e = SHARE.

**Supplementary Table 10. Incremental predictive value of prioritized cardiometabolic and renal biomarkers for incident cardiovascular disease stratified by sex across five prospective cohorts (2002–2022).**

| **Biomarker** | **Metric** | **Male** | | **Female** | | **I² (%) M / F** | **P-interaction** |
| --- | --- | --- | --- | --- | --- | --- | --- |
|  |  | **Pooled estimate (95% CI)** | **P** | **Pooled estimate (95% CI)** | **P** |  |  |
| TyG-WC | ΔC-index | -0.0003 (-0.0010, 0.0005) | 0.495 | 0.0030 (-0.0008, 0.0067) | 0.121 | 0% / 0% | 0.098 |
|  | IDI | 0.0008 (-0.0008, 0.0024) | 0.350 | 0.0017 (0.0007, 0.0027) | 0.001** | 51.2% / 0% | 0.345 |
|  | NRI | 0.0863 (-0.0188, 0.1913) | 0.107 | 0.1014 (0.0441, 0.1587) | <0.001*** | 59.1% / 0% | 0.804 |
| TyG-BMI | ΔC-index | 0.0002 (-0.0005, 0.0009) | 0.572 | 0.0023 (-0.0011, 0.0058) | 0.188 | 0% / 0% | 0.240 |
|  | IDI | 0.0010 (-0.0008, 0.0028) | 0.262 | 0.0015 (0.0003, 0.0027) | 0.016* | 56.1% / 0% | 0.671 |
|  | NRI | 0.0543 (-0.0391, 0.1477) | 0.254 | 0.0897 (0.0332, 0.1463) | 0.002** | 47.3% / 0% | 0.525 |
| WC | ΔC-index | 0.0015 (-0.0010, 0.0041) | 0.246 | 0.0040 (-0.0008, 0.0088) | 0.099 | 0% / 0% | 0.365 |
|  | IDI | 0.0012 (0.0002, 0.0022) | 0.016* | 0.0028 (0.0014, 0.0041) | <0.001*** | 0% / 0% | 0.064 |
|  | NRI | 0.0538 (-0.0289, 0.1364) | 0.202 | 0.1252 (0.0648, 0.1856) | <0.001*** | 41.8% / 0% | 0.172 |
| CysC | ΔC-index | 0.0039 (-0.0024, 0.0102) | 0.229 | 0.0016 (-0.0001, 0.0034) | 0.068 | 74.2% / 53.3% | 0.504 |
|  | IDI | 0.0019 (-0.0004, 0.0042) | 0.099 | 0.0028 (-0.0008, 0.0064) | 0.123 | 73.7% / 89.8% | 0.677 |
|  | NRI | 0.0709 (0.0092, 0.1327) | 0.024* | 0.0958 (0.0413, 0.1502) | <0.001*** | 7.2% / 0% | 0.554 |

Abbreviations: ΔC-index: Change in Harrell’s concordance index; IDI: Integrated discrimination improvement; NRI: Net reclassification improvement; CI: Confidence interval; I²: Heterogeneity statistic; M / F: Male / Female; TyG-WC: Triglyceride-glucose–waist circumference; TyG-BMI: Triglyceride-glucose–body mass index; WC: Waist circumference; CysC: Cystatin C.

P-interaction values were obtained comparing sex-specific random-effects pooled estimates across the five cohorts (HRS, CHARLS, CLHLS, ELSA, and SHARE). When only one cohort was available within a subgroup, between-study heterogeneity (I²) was not estimable (indicated as “-”).

Values are pooled estimates (95% CI) derived from random-effects meta-analyses within each sex. * P < 0.05; ** P < 0.01; *** P < 0.001. Models were adjusted for age, smoking, total cholesterol, antihypertensive medication, high-density lipoprotein cholesterol, and diabetes.
