## Supplemental Figures 1-11 for "Comparative Predictive Performance of 39 Multi-System Biomarkers/Indices for Incident Cardiovascular Disease: A Multi-Cohort Analysis"

**Supplemental Material Figures**

**Supplementary Figure 1. The flow chart of study participant selection.**

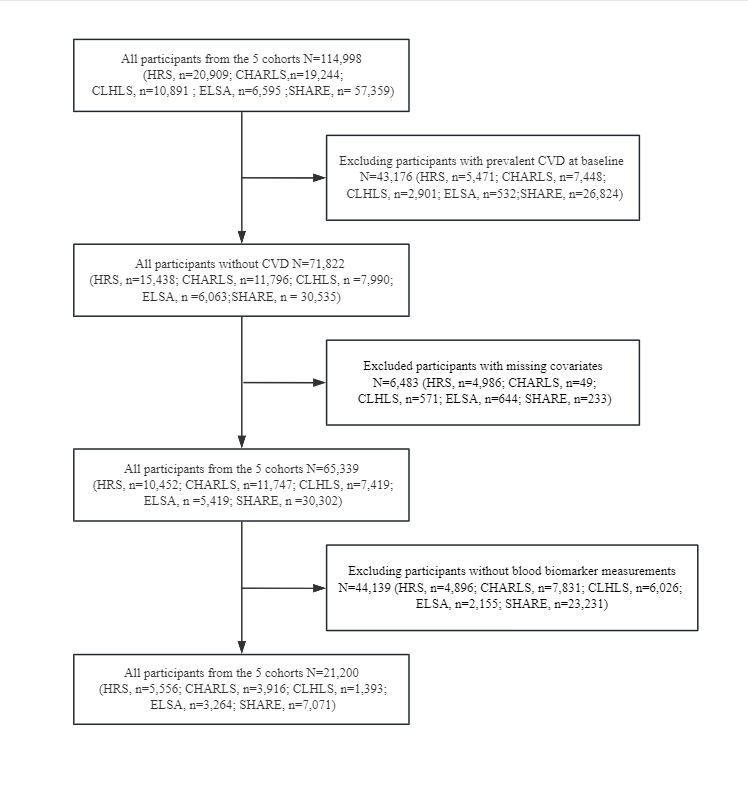

The flow diagram illustrates the sequential inclusion and exclusion criteria applied across the five prospective cohorts. A total of 21,200 eligible participants were finally included in the pooled analysis after sequentially excluding those with prevalent cardiovascular disease at baseline, missing essential covariates, or lacking complete blood biomarker measurements. Abbreviations: CVD: Cardiovascular disease; HRS: Health and Retirement Study; CHARLS: China Health and Retirement Longitudinal Study; CLHLS: Chinese Longitudinal Healthy Longevity Survey; ELSA: English Longitudinal Study of Ageing; SHARE: Survey of Health, Ageing and Retirement in Europe.

**Supplementary Figure 2. Meta-analytic evaluation of longitudinal biomarker associations with incident cardiovascular disease in sensitivity analysis 1 (excluding first-wave incident CVD).**

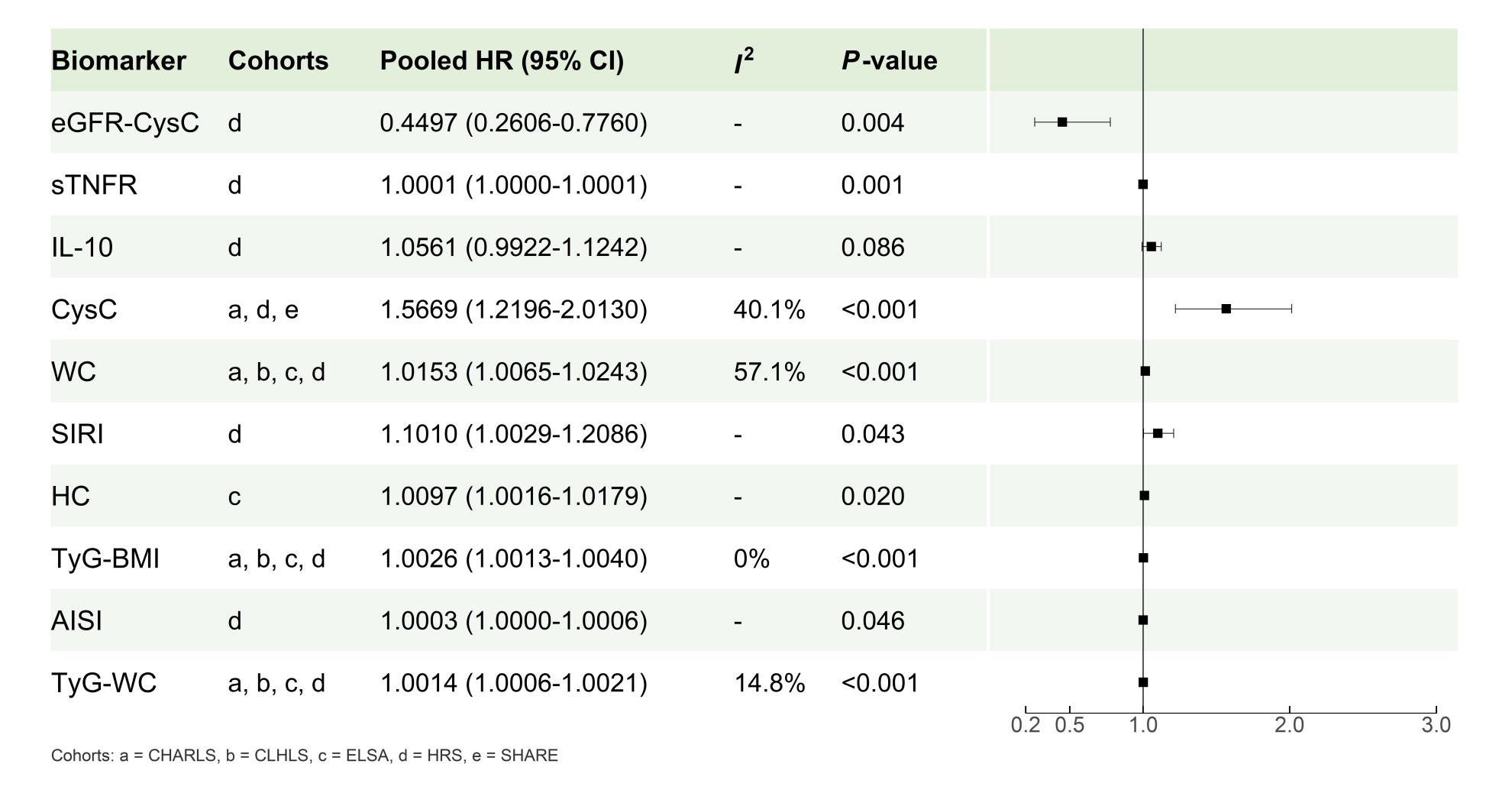

Abbreviations: eGFR-CysC: Estimated glomerular filtration rate based on serum cystatin C; sTNFR: Soluble tumor necrosis factor receptor; IL-10: Interleukin-10; CysC: Cystatin C; WC: Waist circumference; SIRI: Systemic inflammation response index; HC: Hip circumference; TyG-BMI: TyG-body mass index; AISI: Aggregate index of systemic inflammation; TyG-WC: TyG-waist circumference; HRS: Health and Retirement Study; CHARLS: China Health and Retirement Longitudinal Study; CLHLS: Chinese Longitudinal Healthy Longevity Survey; ELSA: English Longitudinal Study of Ageing; SHARE: Survey of Health, Ageing and Retirement in Europe.

Pooled HR (95% CI): pooled hazard ratio and 95% confidence interval; I²: heterogeneity statistic; Cohorts: a = CHARLS, b = CLHLS, c = ELSA, d = HRS, e = SHARE; random-effects meta-analysis was used to pool association estimates from multiple cohorts.

Adjusted for age, sex, smoking, total cholesterol, antihypertensive medication, high-density lipoprotein cholesterol, and diabetes.

**Supplementary Figure 3. Meta-analysis of the incremental predictive value (ΔC-index) of biomarkers for incident cardiovascular disease in sensitivity analysis 1 (excluding first-wave incident CVD).**

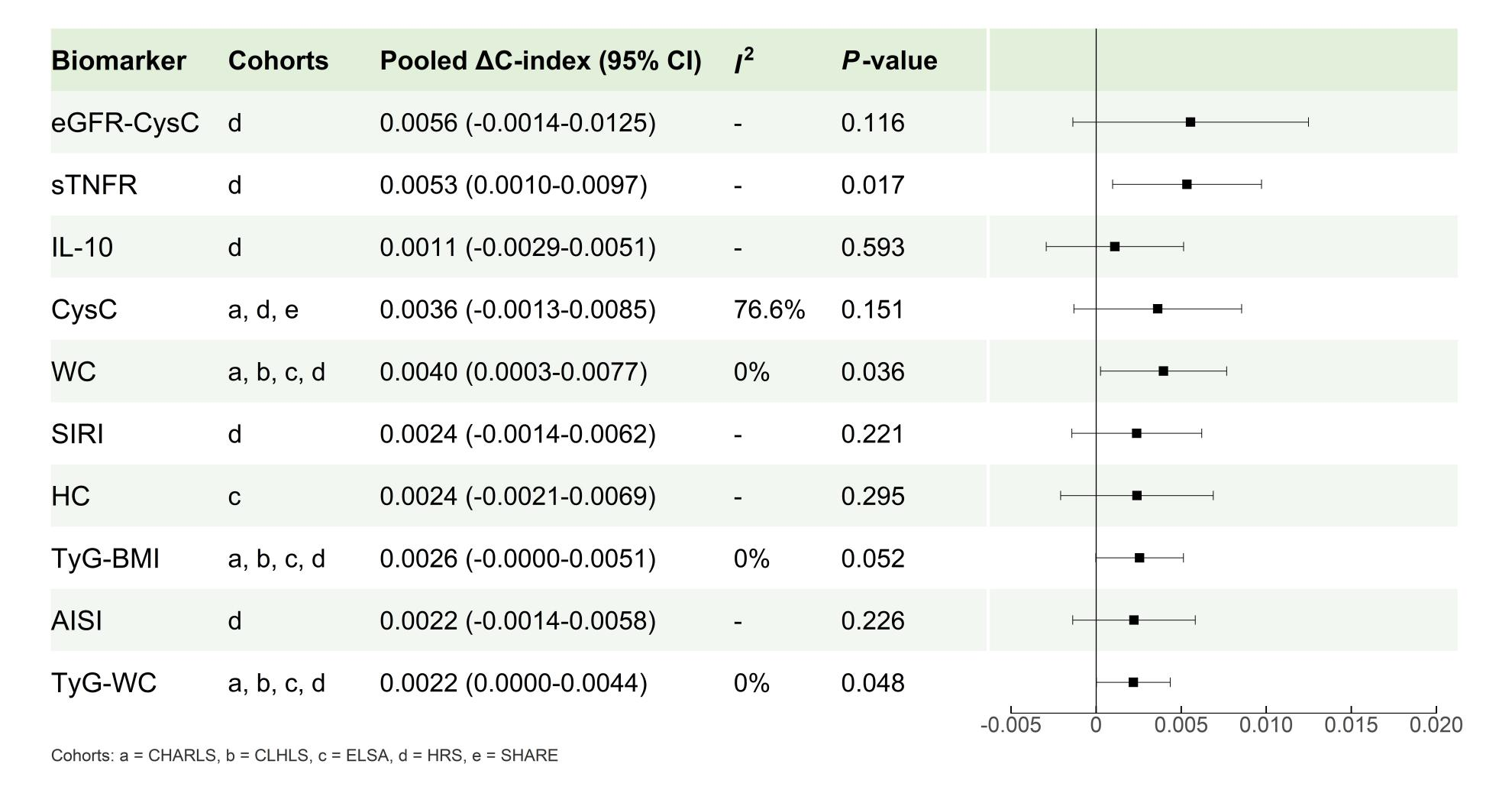

Abbreviations: eGFR-CysC: Estimated glomerular filtration rate based on serum cystatin C; sTNFR: Soluble tumor necrosis factor receptor; IL-10: Interleukin-10; CysC: Cystatin C; WC: Waist circumference; SIRI: Systemic inflammation response index; HC: Hip circumference; TyG-BMI: TyG-body mass index; AISI: Aggregate index of systemic inflammation; TyG-WC: TyG-waist circumference; HRS: Health and Retirement Study; CHARLS: China Health and Retirement Longitudinal Study; CLHLS: Chinese Longitudinal Healthy Longevity Survey; ELSA: English Longitudinal Study of Ageing; SHARE: Survey of Health, Ageing and Retirement in Europe.

Pooled ΔC-index (95% CI): pooled change in Harrell’s concordance index and 95% confidence interval; I²: heterogeneity statistic; Cohorts: a = CHARLS, b = CLHLS, c = ELSA, d = HRS, e = SHARE; random-effects meta-analysis was used to pool incremental discrimination estimates from multiple cohorts.

Adjusted for age, sex, smoking, total cholesterol, antihypertensive medication, high-density lipoprotein cholesterol, and diabetes.

**Supplementary Figure 4. Meta-analytic evaluation of biomarker risk reclassification (NRI and IDI) for incident cardiovascular disease in sensitivity analysis 1 (excluding first-wave incident CVD).**

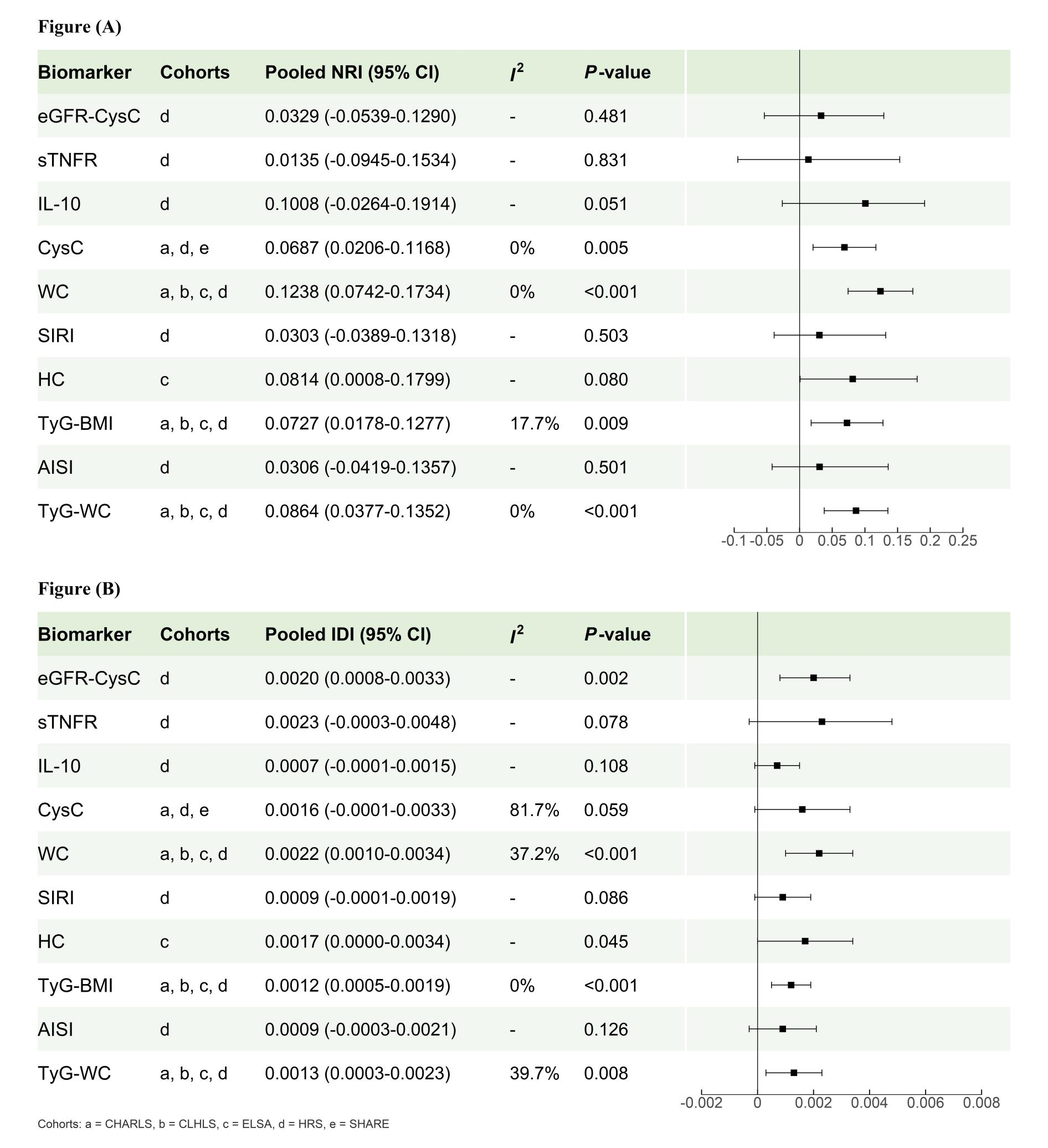

Abbreviations: eGFR-CysC: Estimated glomerular filtration rate based on serum cystatin C; sTNFR: Soluble tumor necrosis factor receptor; IL-10: Interleukin-10; CysC: Cystatin C; WC: Waist circumference; SIRI: Systemic inflammation response index; HC: Hip circumference; TyG-BMI: TyG-body mass index; AISI: Aggregate index of systemic inflammation; TyG-WC: TyG-waist circumference; HRS: Health and Retirement Study; CHARLS: China Health and Retirement Longitudinal Study; CLHLS: Chinese Longitudinal Healthy Longevity Survey; ELSA: English Longitudinal Study of Ageing; SHARE: Survey of Health, Ageing and Retirement in Europe. NRI: Net reclassification improvement; IDI: Integrated discrimination improvement.

Pooled NRI (95% CI) / Pooled IDI (95% CI): pooled net reclassification improvement (Figure A) and integrated discrimination improvement (Figure B) with 95% confidence interval; I²: heterogeneity statistic; Cohorts: a = CHARLS, b = CLHLS, c = ELSA, d = HRS, e = SHARE; random-effects meta-analysis was used to pool reclassification estimates from multiple cohorts.

Adjusted for age, sex, smoking, total cholesterol, antihypertensive medication, high-density lipoprotein cholesterol, and diabetes.

**Supplementary Figure 5. Meta-analytic evaluation of longitudinal biomarker associations with incident cardiovascular disease in sensitivity analysis 2 (excluding baseline hypertension or diabetes).**

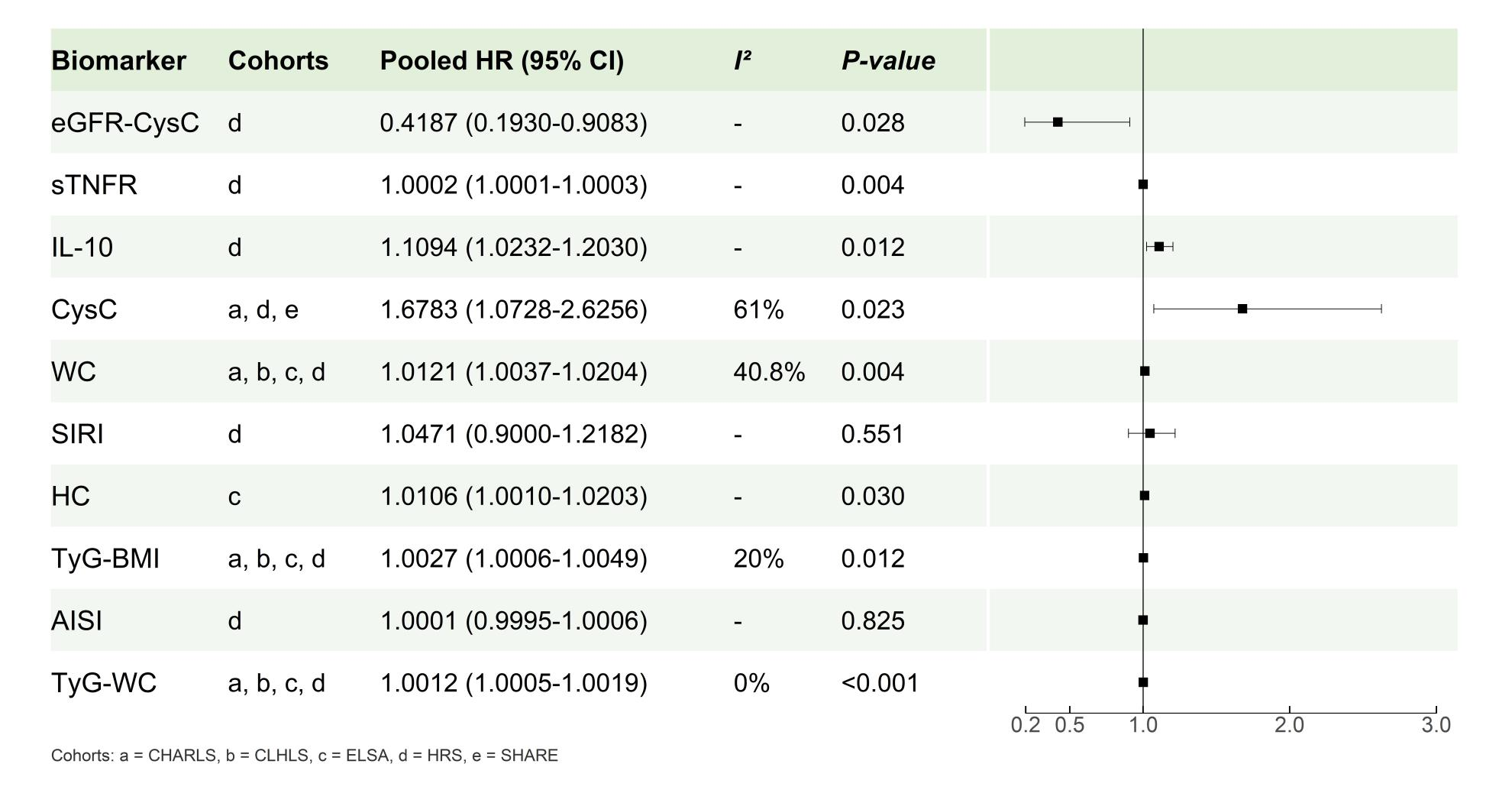

Abbreviations: eGFR-CysC: Estimated glomerular filtration rate based on serum cystatin C; sTNFR: Soluble tumor necrosis factor receptor; IL-10: Interleukin-10; CysC: Cystatin C; WC: Waist circumference; SIRI: Systemic inflammation response index; HC: Hip circumference; TyG-BMI: TyG-body mass index; AISI: Aggregate index of systemic inflammation; TyG-WC: TyG-waist circumference; HRS: Health and Retirement Study; CHARLS: China Health and Retirement Longitudinal Study; CLHLS: Chinese Longitudinal Healthy Longevity Survey; ELSA: English Longitudinal Study of Ageing; SHARE: Survey of Health, Ageing and Retirement in Europe.

Pooled HR (95% CI): pooled hazard ratio and 95% confidence interval; I²: heterogeneity statistic; Cohorts: a = CHARLS, b = CLHLS, c = ELSA, d = HRS, e = SHARE; random-effects meta-analysis was used to pool association estimates from multiple cohorts.

Adjusted for age, sex, smoking, total cholesterol, antihypertensive medication, high-density lipoprotein cholesterol, and diabetes.

**Supplementary Figure 6. Meta-analysis of the incremental predictive value (ΔC-index) of biomarkers for incident cardiovascular disease in sensitivity analysis 2 (excluding baseline hypertension or diabetes).**

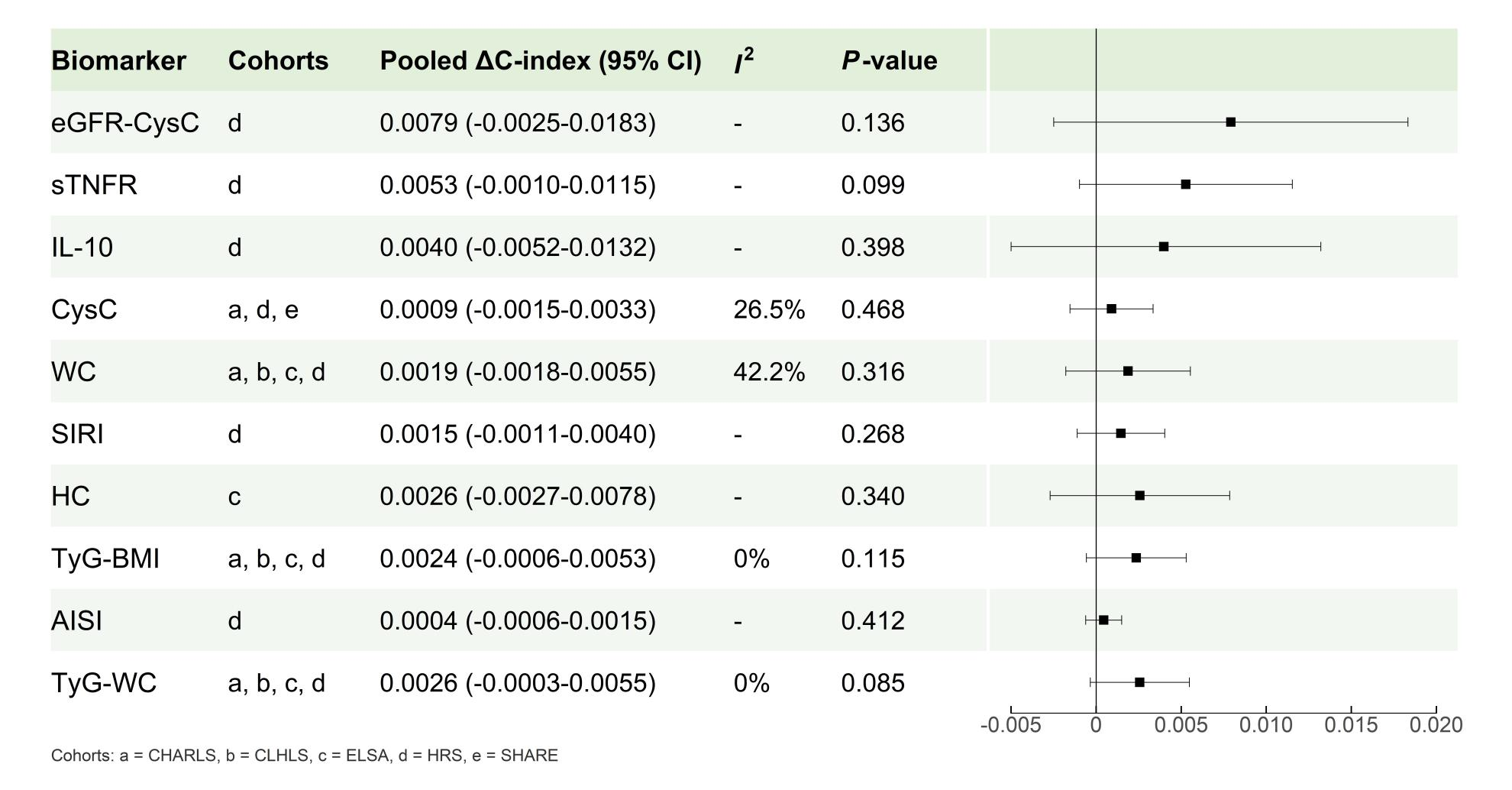

Abbreviations: eGFR-CysC: Estimated glomerular filtration rate based on serum cystatin C; sTNFR: Soluble tumor necrosis factor receptor; IL-10: Interleukin-10; CysC: Cystatin C; WC: Waist circumference; SIRI: Systemic inflammation response index; HC: Hip circumference; TyG-BMI: TyG-body mass index; AISI: Aggregate index of systemic inflammation; TyG-WC: TyG-waist circumference; HRS: Health and Retirement Study; CHARLS: China Health and Retirement Longitudinal Study; CLHLS: Chinese Longitudinal Healthy Longevity Survey; ELSA: English Longitudinal Study of Ageing; SHARE: Survey of Health, Ageing and Retirement in Europe.

Pooled ΔC-index (95% CI): pooled change in Harrell’s concordance index and 95% confidence interval; I²: heterogeneity statistic; Cohorts: a = CHARLS, b = CLHLS, c = ELSA, d = HRS, e = SHARE; random-effects meta-analysis was used to pool incremental discrimination estimates from multiple cohorts.

Adjusted for age, sex, smoking, total cholesterol, antihypertensive medication, high-density lipoprotein cholesterol, and diabetes.

**Supplementary Figure 7. Meta-analytic evaluation of biomarker risk reclassification (NRI and IDI) for incident cardiovascular disease in sensitivity analysis 2 (excluding baseline hypertension or diabetes).**

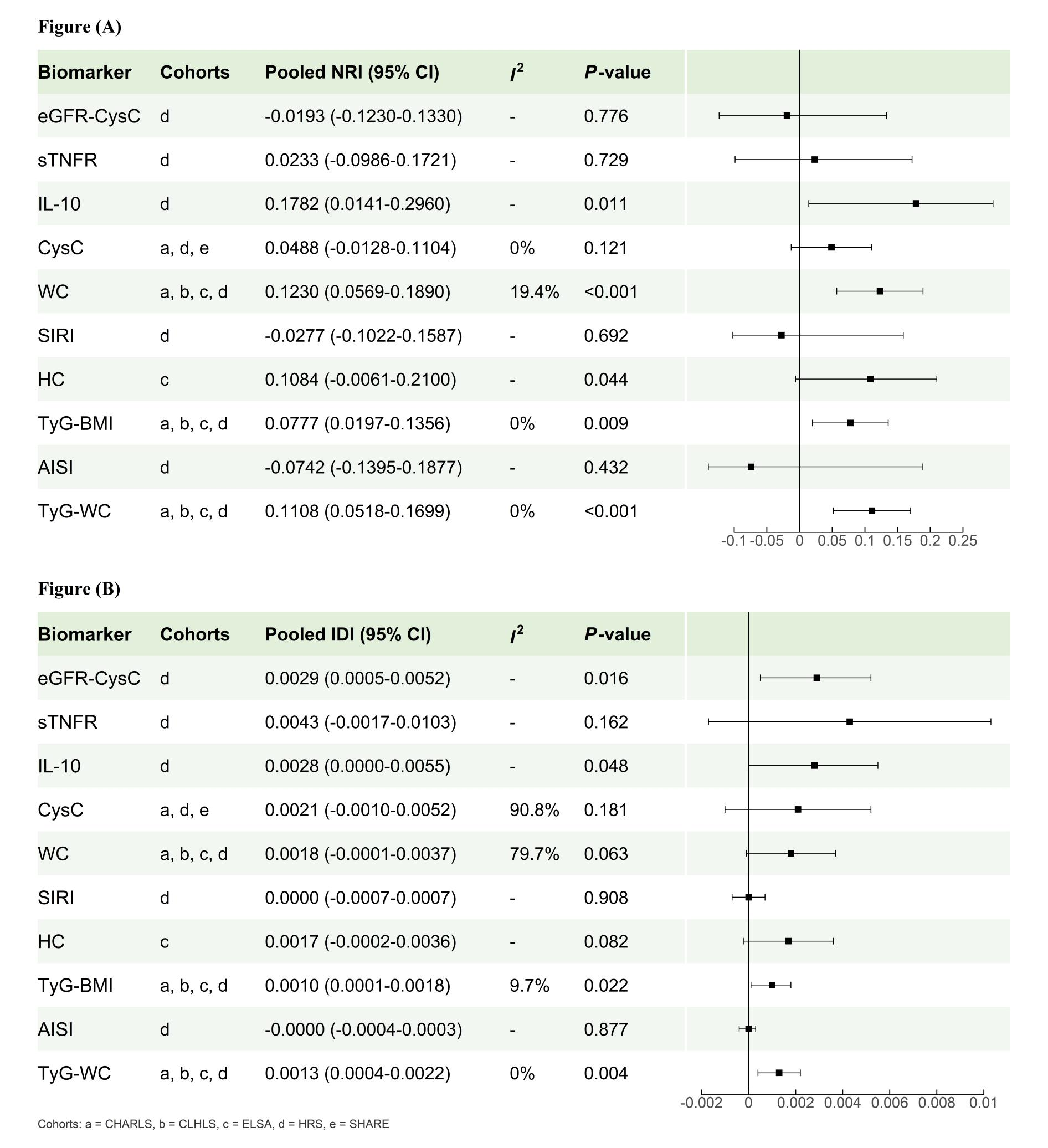

Abbreviations: eGFR-CysC: Estimated glomerular filtration rate based on serum cystatin C; sTNFR: Soluble tumor necrosis factor receptor; IL-10: Interleukin-10; CysC: Cystatin C; WC: Waist circumference; SIRI: Systemic inflammation response index; HC: Hip circumference; TyG-BMI: TyG-body mass index; AISI: Aggregate index of systemic inflammation; TyG-WC: TyG-waist circumference; HRS: Health and Retirement Study; CHARLS: China Health and Retirement Longitudinal Study; CLHLS: Chinese Longitudinal Healthy Longevity Survey; ELSA: English Longitudinal Study of Ageing; SHARE: Survey of Health, Ageing and Retirement in Europe. NRI: Net reclassification improvement; IDI: Integrated discrimination improvement.

Pooled NRI (95% CI) / Pooled IDI (95% CI): pooled net reclassification improvement (Figure A) and integrated discrimination improvement (Figure B) with 95% confidence interval; I²: heterogeneity statistic; Cohorts: a = CHARLS, b = CLHLS, c = ELSA, d = HRS, e = SHARE; random-effects meta-analysis was used to pool reclassification estimates from multiple cohorts.

Adjusted for age, sex, smoking, total cholesterol, antihypertensive medication, high-density lipoprotein cholesterol, and diabetes.

**Supplementary Figure 8. Two-stage machine learning feature selection and variable importance ranking (LASSO and Random Forest) across the five cohorts.**
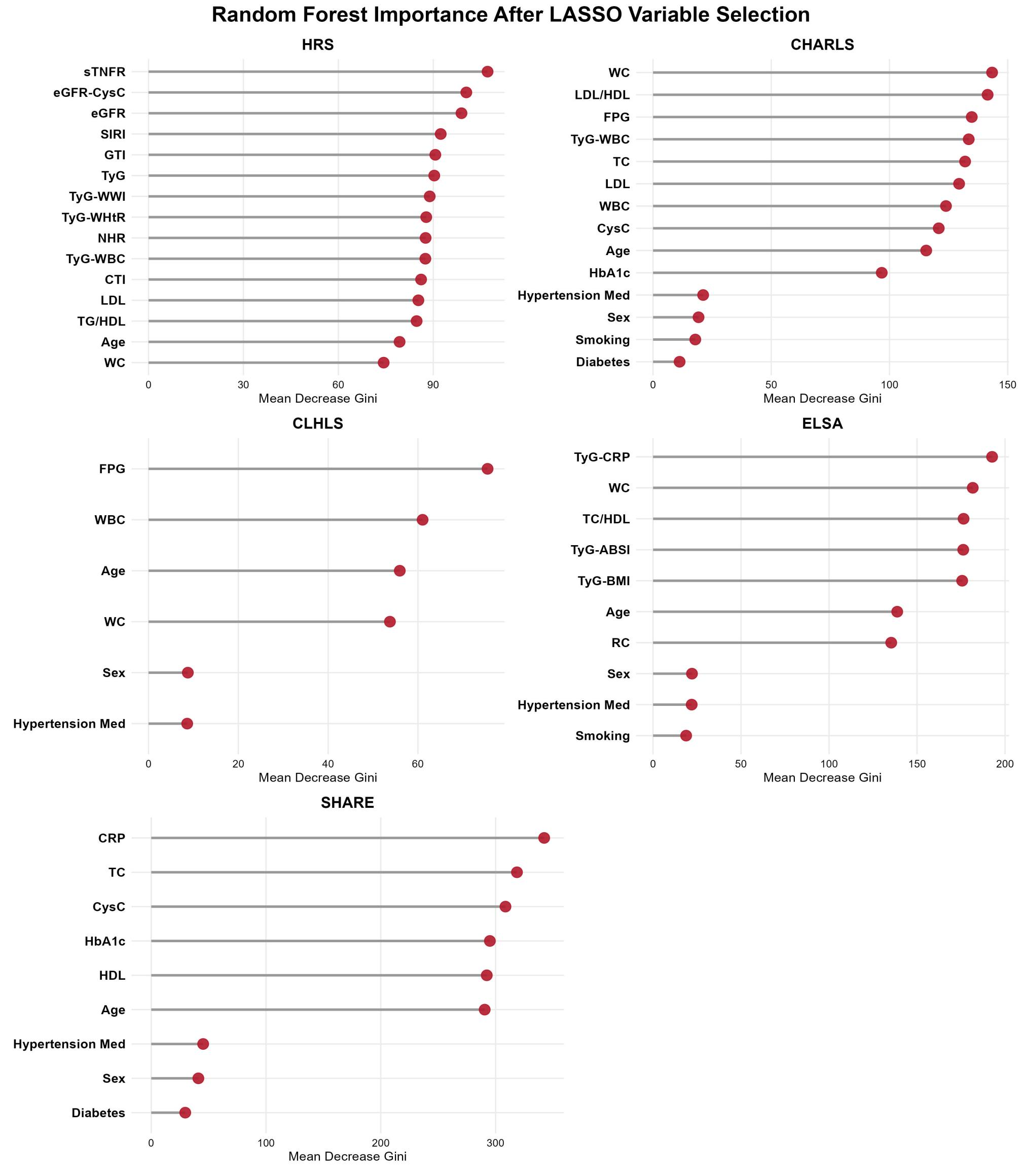

The variables listed on the y-axis represent the core predictors retained after implementing a Least Absolute Shrinkage and Selection Operator (LASSO) penalized regression (using 10-fold cross-validation at the optimal λ_min_) to eliminate multicollinearity. The x-axis indicates the relative importance of each feature in predicting cardiovascular disease risk, quantified by the Mean Decrease Gini from the Random Forest models. Missing covariate data were addressed using multiple imputation by chained equations (MICE) prior to the machine learning analyses.

Abbreviations: sTNFR: Soluble tumor necrosis factor receptor; eGFR: Estimated glomerular filtration rate; CysC: Cystatin C; SIRI: Systemic inflammation response index; GTI: Glucose-to-triglyceride index; TyG: Triglyceride-glucose index; WWI: Weight-adjusted waist index; WHtR: Waist-to-height ratio; NHR: Neutrophil-to-high-density lipoprotein ratio; WBC: White blood cell; CTI: C-reactive protein–triglyceride-glucose index; LDL: Low-density lipoprotein cholesterol; TG: Triglyceride; HDL: High-density lipoprotein cholesterol; WC: Waist circumference; FPG: Fasting plasma glucose; TC: Total cholesterol; HbA1c: Glycated hemoglobin; CRP: C-reactive protein; ABSI: A body shape index; BMI: Body mass index; RC: Remnant cholesterol; HRS: Health and Retirement Study; CHARLS: China Health and Retirement Longitudinal Study; CLHLS: Chinese Longitudinal Healthy Longevity Survey; ELSA: English Longitudinal Study of Ageing; SHARE: Survey of Health, Ageing and Retirement in Europe.

**Supplementary Figure 9. Multivariable Cox regression analysis of HR for cardiovascular mortality prediction across biomarkers in the NHANES.**

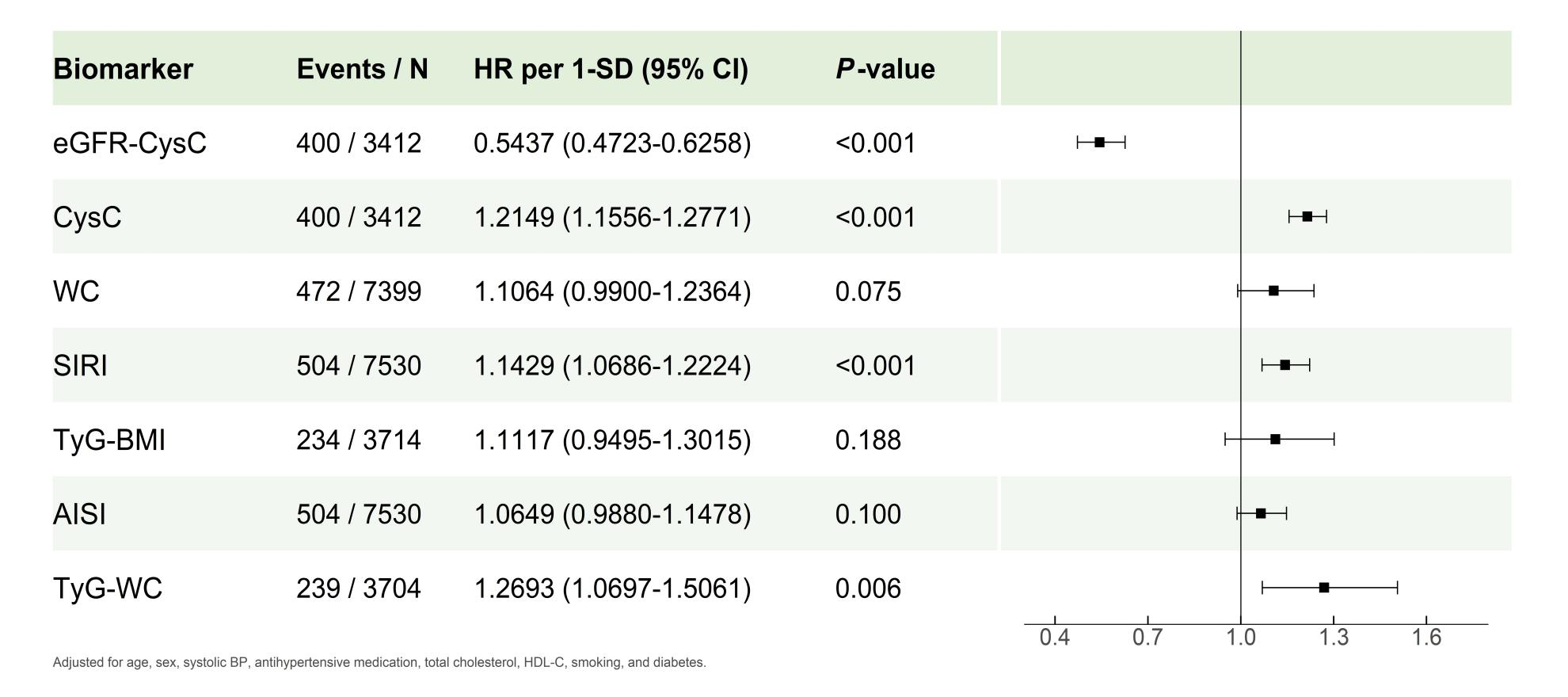

Abbreviations: eGFR-CysC: Estimated glomerular filtration rate based on serum cystatin C; CysC: Cystatin C; WC: Waist circumference; SIRI: Systemic inflammation response index; TyG-BMI: TyG-body mass index; AISI: Aggregate index of systemic inflammation; TyG-WC: TyG-waist circumference; NHANES: National Health and Nutrition Examination Survey; HR: Hazard ratio; SD: Standard deviation; CI: Confidence interval.

Events / N: number of cardiovascular deaths / total number of participants evaluated; HR per 1-SD (95% CI): hazard ratio per 1-standard deviation increment with 95% confidence interval; multivariable Cox proportional hazards regression was applied to estimate the risk of cardiovascular mortality.

Adjusted for age, sex, systolic blood pressure, antihypertensive medication, total cholesterol, high-density lipoprotein cholesterol, smoking, and diabetes.

**Supplementary Figure 10. Incremental discrimination improvement (ΔC-index) for cardiovascular mortality prediction across biomarkers in the NHANES.**

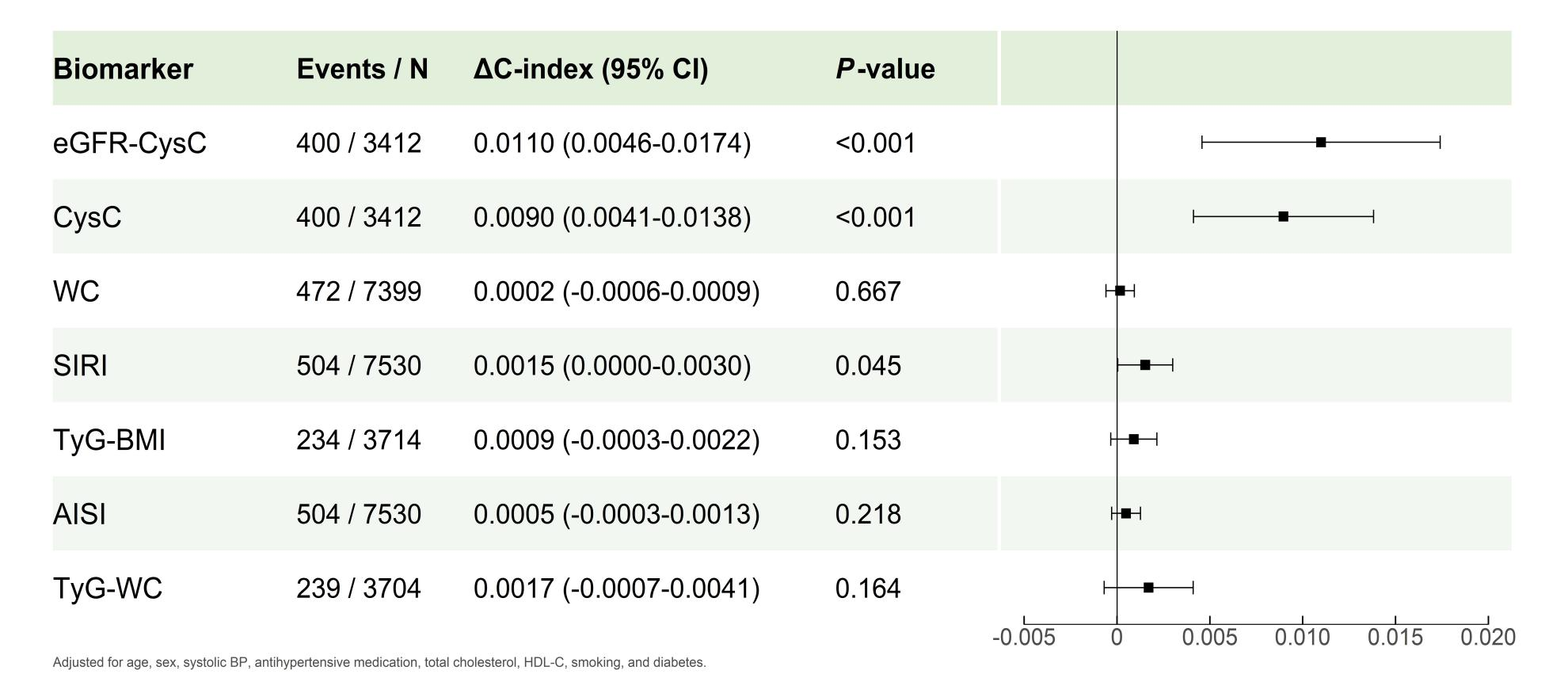

Abbreviations: eGFR-CysC: Estimated glomerular filtration rate based on serum cystatin C; CysC: Cystatin C; WC: Waist circumference; SIRI: Systemic inflammation response index; TyG-BMI: TyG-body mass index; AISI: Aggregate index of systemic inflammation; TyG-WC: TyG-waist circumference; NHANES: National Health and Nutrition Examination Survey; C-index: Concordance index; CI: Confidence interval.

Events / N: number of cardiovascular deaths / total number of participants evaluated; ΔC-index (95% CI): change in Harrell’s concordance index with 95% confidence interval beyond the baseline Framingham risk model; paired Wald Z-test was applied to evaluate incremental discriminatory performance.

Adjusted for age, sex, systolic blood pressure, antihypertensive medication, total cholesterol, high-density lipoprotein cholesterol, smoking, and diabetes.

**Supplementary Figure 11. Continuous NRI and IDI for cardiovascular mortality prediction across biomarkers in the NHANES.**

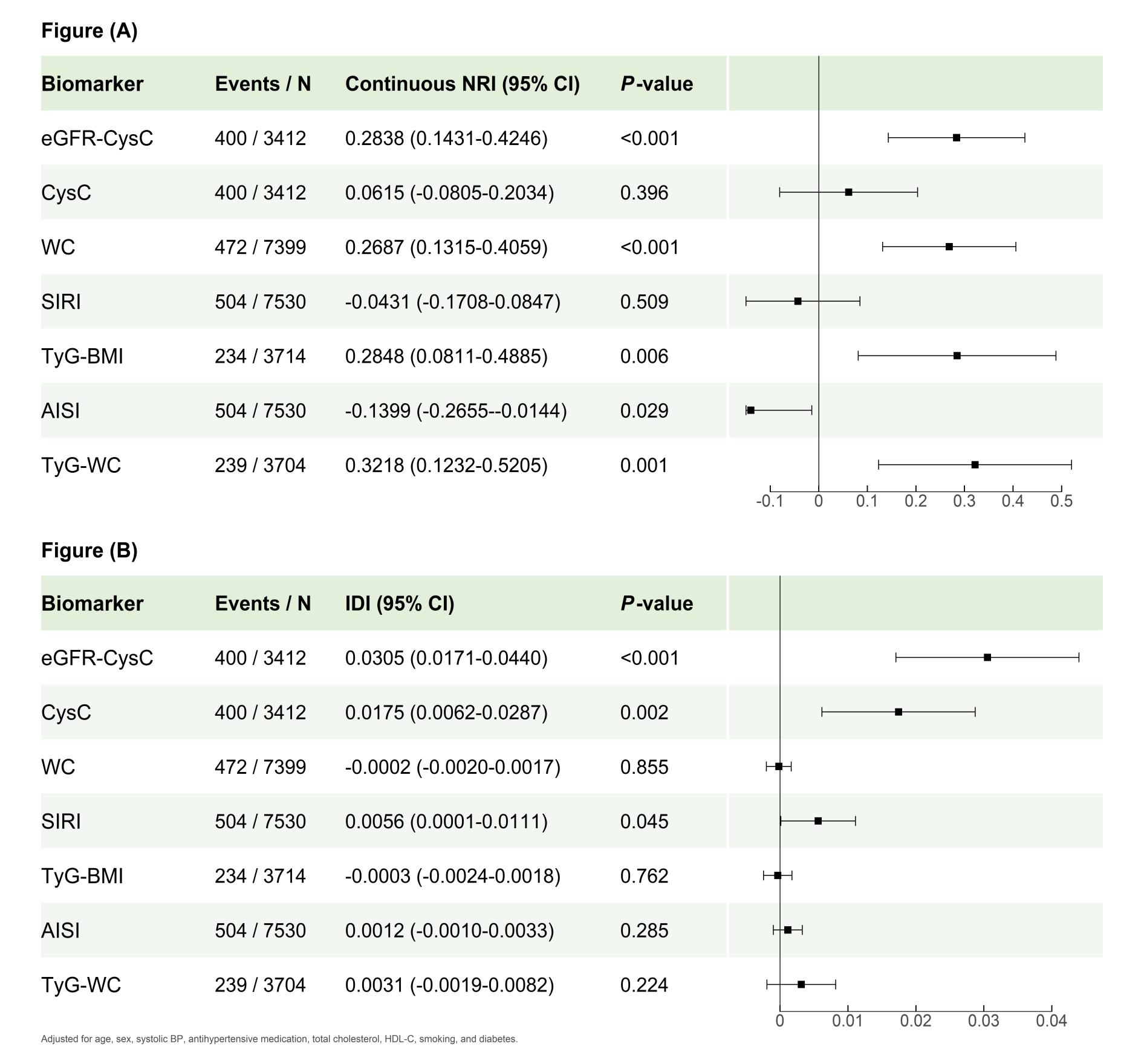

Abbreviations: eGFR-CysC: Estimated glomerular filtration rate based on serum cystatin C; CysC: Cystatin C; WC: Waist circumference; SIRI: Systemic inflammation response index; TyG-BMI: TyG-body mass index; AISI: Aggregate index of systemic inflammation; TyG-WC: TyG-waist circumference; NHANES: National Health and Nutrition Examination Survey; NRI: Net reclassification improvement; IDI: Integrated discrimination improvement; CI: Confidence interval.

Events / N: number of cardiovascular deaths / total number of participants evaluated; Continuous NRI (95% CI) / IDI (95% CI): 10-year continuous NRI (Figure A) and IDI (Figure B) with 95% confidence interval; survival-based reclassification models were applied to quantify 10-year incremental predictive value beyond the baseline Framingham risk model.

Adjusted for age, sex, systolic blood pressure, antihypertensive medication, total cholesterol, high-density lipoprotein cholesterol, smoking, and diabetes.
